# Successive and transient states with unique microbial and host signatures underlie CPE decolonization and global gut microbiome recovery

**DOI:** 10.64898/2026.12.02.26369364

**Authors:** Jean-Sebastien Gounot, Yue Yuan On, Clarice Pohan, Jing Ying Tin, Fathinah Binte Mohamed Jaffar, Jie Yin Chua, Allie Yin Lim, Song Qi Dennis Loy, Vanessa Koh, David Chien Lye, Oon Tek Ng, Kalisvar Marimuthu, Niranjan Nagarajan

## Abstract

Carbapenemase-producing Enterobacterales (CPE) are a critical-priority threat to global healthcare, combining increasing resistance to last-resort carbapenem antibiotics with rapid dissemination across gut commensals. Despite intensive efforts to develop decolonization strategies, how CPE carriage resolves spontaneously in the human gut remains undefined, leaving a gap with important translational implications. Using nearly 800 longitudinally sampled stool metagenomes from individuals with well-documented colonization status for CPE, we describe here how CPE clearance tracks gut microbiome recovery. This analysis reveals a microbiome recovery network with distinct trajectories and comprising multiple successive states, each defined by unique microbial compositions, functional profiles, and host-associated signatures. Although high gut microbiome diversity is rapidly re-established during early recovery states, we show that only the stable endpoint states in these trajectories have high CPE decolonization rates. Conversely, intermediate states account for a disproportionate share of samples from individuals with long-term colonization and show significantly elevated gut inflammation levels. Using this framework, we identified a microbial guild associated with *K. pneumoniae* decolonization and gut microbiome recovery, characterized by a high prevalence of *Blautia* species. Functional analyses highlighted anti-inflammatory polyamines as a hallmark of later stages of recovery associated with *Blautia* species, indicative of bacterial contributions to modulating host inflammation and enabling stable states with resistance to CPE colonization. Expanding our recovery trajectories analysis to a global set of 4,834 metagenomes validated the ubiquity of these recovery stages across cohorts and conditions, and further identified microbial taxa and functions associated with stable states. Together, these findings provide a comprehensive view of gut microbiome dynamics and recovery underlying CPE decolonization, underscoring the need to consider both microbial ecology and host factors when designing interventions promoting AMR decolonization.

## Introduction

Increasing resistance to carbapenems is a major and growing worldwide public health threat due to the lack of effective and safe treatment options^1–4^, and one that is currently classified as a critical priority by the World Health Organization. While considerable attention has been devoted to epidemiology^5^ and alternative treatment strategies for infections^6–9^, understanding the ecological mechanisms that favour decolonization of antimicrobial resistant (AMR) pathogens remains essential for breaking the chain of transmission^10–12^. Knowledge of microbial guilds and functions that support the establishment of stable and resilient communities could help promote resistance to long-term colonization and reduce the risk of population reservoirs^13^ arising from nosocomial^14,15^ and community transmission.

Healthy gut microbiota have long been associated with protective functions against the principal pathogen carriers of AMR^16^, with several microbial biomarkers associated with CPE decolonization^12,17–21^ and *Enterobacteriaceae* abundance^22^. These insights have prompted interest in using fecal microbiota transplantation^23–25^, and developing synthetic microbial consortia to act as decolonizers^26^. Furthermore, loss of gut microbial functional capacity due to perturbations such as antibiotic usage is known to lead to highly dysbiotic states that favour prolonged colonization by AMR bacteria, increasing the risk of life-threatening infections^27–31^. Thus, understanding gut microbiome dynamics and the mechanisms underlying functional recovery is critical to both infection prevention and reducing AMR dissemination^32–35^.

Gut microbiome recovery after antibiotic exposure is a dynamic and complex process^36^. Trajectories can vary substantially between individuals, where some species can remain undetectable for months or years, and different components of the gut ecosystem return on uncorrelated timescales^17,37–41^. Past studies have linked diet^42^, host genetics^43^ and microbial cross-feeding^44^ to post-antibiotic recovery, while some probiotics^45^ and sugar consumption have been found to disrupt microbiome recovery with prolonged *Enterococcus* expansion^46^. Notably, intestinal inflammation was shown to favour the expansion of facultative anaerobes^47,48^ and has been associated with *Klebsiella pneumoniae* colonization in humans^49^, but how inflammation modulates gut microbiome recovery remains largely uncharacterized. This limitation is most acute for AMR, where recovery has rarely been connected to a colonization outcome, and for which vulnerable populations are likely to present unique host and environmental configurations limiting intervention efficacy.

We sought to address this knowledge gap by generating extensive shotgun metagenomic data from a large longitudinal cohort tracking CPE colonization. Combining our dataset with existing data (n=286 subjects, n=893 metagenomes) allowed us to systematically map gut microbial states spanning decolonization trajectories. Using temporal information from the cohorts, we found that the decolonization process involves transitions through multiple intermediate states that can vary across subjects. From this perspective, we observed that full decolonization is much more common following >30 day retention in stable, high-diversity microbial states, while intermediate states are enriched among individuals who experience prolonged CPE colonization. Analysis of gut inflammation markers across a large subset of representative samples (n=255) revealed significantly higher inflammation in intermediate microbiome states, indicating that completion of human gut microbial recovery depends on host as well as microbial factors. We additionally identified a 24-species microbial guild marked by prevalence of *Blautia* species and enriched in anti-inflammatory functions from polyamine production that associate with transitions to stable states, suggesting a bacterial role in modulating host inflammation to attain microbiome stability. Finally, we extended our microbial state network to 4,834 gut microbiome profiles from 16 studies on post-antibiotic recovery and inflammatory bowel diseases (IBD), to demonstrate the ubiquity of unstable intermediate states across diverse microbiomes, especially among elderly subjects. Leveraging this dataset, we further found that the 24-species guild is globally associated with stable microbiome states across different ethnicities and conditions. These findings provide an essential foundation for developing strategies that promote gut microbial ecological resilience and restoration of colonization resistance against high-priority AMR pathogens.

## Results

### CPE decolonization is associated with a broad microbiome-wide taxonomic signature and shared microbial functions with carrier-specific modulations

To study the CPE decolonization process across diverse individuals, a large cohort of subjects was recruited as part of the Carbapenemase-Producing *Enterobacteriaceae* in Singapore (CaPES) study, with longitudinal follow-up at 12 timepoints across one year (n=142; **Figure 1A**; **Methods**). CPE colonization status was determined based on PCR detection of the main carbapenemase genes from stool samples^50^ and confirmed by culture (hereafter CPE^+^ and CPE^−^**, Supplementary Table 1**). The cohort included family members (n=16) and hospitalized subjects without CPE colonization (n=41; negative index) as controls, providing a well-suited setting to study CPE-colonization-specific microbiome dynamics.

**Figure 1.**
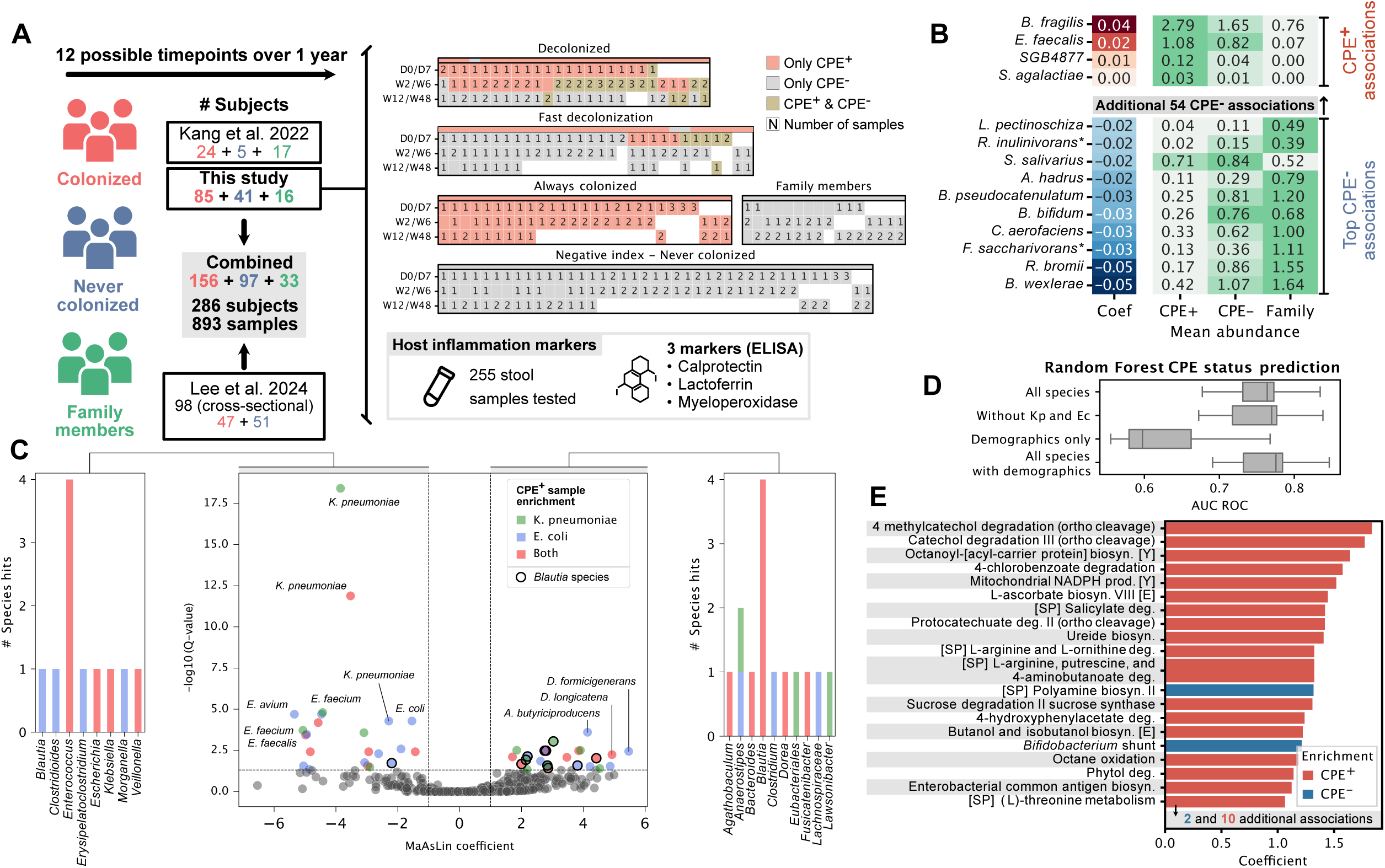
CPE colonization is linked to shared and carrier-specific signatures. **A**. Schematic representation of the three datasets used in the study (left), including a more detailed representation of the newly generated longitudinal cohort (right). For each calendar view, top horizontal bars represent subject colonization status at recruitment. Each cell number represents the number of sequenced stool samples for a subject/time-period pair. **B**. Global differential abundance analysis of species associated with CPE colonization using a multi-cohort meta-analysis, with species-associated coefficients (left) and mean abundance in the 3 main sample categories (CPE positive, negative, and family members). Species annotated with an asterisk were associated with CPE decolonization in previous studies. Only species with the highest coefficient and q-value ≤ 0.05 are represented here. **C**. Species-specific differential abundance analysis, with either CPE^+^ *E. coli* and *K. pneumoniae* rich samples, or both (≥ 1% abundance) against family members CPE^−^ samples, with each axis representing the association coefficients (x-axis) and −log 10 q-values (y-axis). Dotted lines represent fixed thresholds at 0.05 (q-value) and −1/1 (coefficient). The number of species passing those thresholds was summed by genus and represented in the adjacent barplots. Barplot “both” values contain either species found with each species-specific association or found in the joint analysis. Black-outlined points highlight *Blautia* species associations. **D**. Machine learning prediction of CPE status based on taxonomic and sample metadata information. Each boxplot shows the distribution of AUC-ROC values across folds (n=5). Abbreviations were used for *K. pneumoniae* (Kp) and *E. coli* (Ec). **E.** Association coefficients from differential pathway abundance analyses between CPE^+^ and CPE^−^ samples. Only the 20 strongest significant results (q-value < 0.05) are displayed. Words were shortened for biosynthesis (biosynt.), degradation (deg.) and production (prod.), while abbreviations were used for [SP] super-pathway, [Y] yeast and [E] engineered.

Stool samples were selected to cover different sampling periods and subjected to deep shotgun metagenomic sequencing, generating >5.8 billion paired-reads in total and >13 million paired-reads on average per sample (n=432 metagenomic datasets; **Figure 1A**, **Supplementary Figure 1**; **Methods**). To explore the relationship between CPE colonization and gut inflammation, we also subjected a representative set of stool samples (n=255) to enzyme-linked immunosorbent assays (ELISA) against gut biomarkers associated with inflammation^51^ (**Figure 1A**; **Methods**). To broaden the range of CPE colonization contexts sampled and strengthen the resolution of downstream association analyses, we augmented this dataset with publicly available shotgun data from our earlier longitudinal Singaporean cohort^17^ (n=46 subjects) and an independent cross-sectional Korean ICU cohort^18^ (n=98 subjects). All samples were processed uniformly to reduce inter-study variability, and subjected to batch-effect correction using a zero-inflated empirical Bayes adjustment^52^ (n=893 metagenomes; **Methods**). Minimal variability was observed across batches before and after correction (PERMANOVA adonis2 R^2^=0.026 and 0.016, respectively; p-values<0.001), enabling robust analysis across cohorts.

Leveraging the size of our dataset, we first conducted a batch-controlled differential abundance analysis^52^ identifying a comprehensive set of species associated with CPE status (n=68; **Figure 1B, Supplementary Table 2**), substantially expanding on our prior report of 9 species^17^. While the vast majority (n=64) of these species were linked to CPE^−^ status, four were CPE^+^ associated: *Bacteroides fragilis, Enterococcus faecalis*, *Streptococcus agalactiae* and one candidate species (SGB4877). Specifically, *B. fragilis* and *E. faecalis* are known to be increasingly antibiotic resistant (including to carbapenems^53–55^), while *E. faecalis* can function as an ecological enabler for pathobiont colonization^56–58^. On the other hand, *S. agalactiae* is commonly associated with neonatal sepsis^59^ but is described as sensitive to a broad range of antibiotics^60^ suggesting an opportunistic colonization in conjunction with CPE species.

In contrast, species associated with CPE^−^ status were represented by several keystone gut commensals, with *Blautia wexlerae* and *Ruminococcus bromii* being among the most significantly enriched species (**Figure 1B**). Intriguingly, comparisons with species identified in prior studies based on meta-analysis of multiple cohorts^22^ (negative association with *Enterobacteriaceae* presence) or studies in mouse models^26^ (for *K. pneumoniae* decolonization) revealed minimal overlap (3/68 and 1/68; **Supplementary Figure 2**). This limited concordance could be due to a mismatch in the populations that are being studied (general population versus CPE carriers and family members). In addition, we noted that some species identified as potential *K. pneumoniae* inhibitors in a previous study were found enriched in *Escherichia coli* rich CPE^+^ samples (e.g. *Clostridium innocuum*; **Supplementary Figure 2**). Overall, our data highlight the value of studies in representative patient cohorts for identifying taxa that could play a generalizable role in inhibiting gut colonization by CPE species.

Based on prior observations that common CPE species such as *K. pneumoniae* and *E. coli* can have distinct dynamics during colonization^17^ (also seen in terms of lack of correlation in their abundances; **Supplementary Figure 3**), we further identified associations in different groups of CPE carriers (relative abundance ≥1%). This analysis revealed mostly *E. coli* specific (n=13) and shared (n=12) associations, including a joint enrichment of *Blautia, Bifidobacterium* and *Phocaeicola* species in CPE^−^ samples (**Supplementary Figure 4**). Interestingly, a stronger depletion of *Blautia* species in CPE^+^ samples was found when only family members were used as CPE^−^ controls (**Figure 1C**). This suggests that *Blautia* levels track a more complete restoration of the gut microbiome, which some hospitalized CPE^−^ subjects, despite testing negative, may not yet have reached to the same extent as family members. In addition, several *Enterococcus* species were found associated with both *K. pneumoniae* and *E. coli* carrying CPE^+^ samples, emphasizing their potential role as shared enablers of CPE colonization. To test whether this global signature could predict colonization status, we trained a random forest model on microbial taxonomic information achieving a moderate AUC-ROC value (0.77; **Figure 1D**, **Methods**). Similar performance was obtained when *K. pneumoniae* and *E. coli* were excluded, while the use of demographic data exhibited lesser predictive power (AUC-ROC=0.6), and only marginally improved the microbiome-based model (AUC-ROC=0.78), highlighting the higher but incomplete predictive utility of microbiome signatures for CPE colonization status.

Differential pathway abundance analyses between CPE status groups highlighted several significant differences, with a large majority being enriched in CPE^+^ samples (>85%; **Figure 1E**). The top pathways were enriched for aerobic metabolic processes (e.g., ortho-cleavage pathways) and yeast-related functions, consistent with the capacity of opportunistic yeasts to exploit a dysbiotic gut. Interestingly, the polyamine biosynthesis II pathway, which produces a group of organic compounds widely associated with reduced inflammation^61–63^, was found to be the most enriched pathway in CPE^−^ samples, suggesting that CPE decolonization might be linked to bacterially encoded anti-inflammatory functions. Together, these results define a taxonomic and functional signature of CPE colonization that is reproducible across cohorts, yet with moderate predictive performance and some species-specific patterns. This residual variability suggests that a single cross-sectional signature captures CPE colonization incompletely, motivating a longitudinal view of the microbiome states underlying it.

### Multiple intermediate microbiome states define distinct CPE decolonization trajectories across subjects

Leveraging the longitudinal nature of our datasets, we investigated the alpha and beta diversity of microbiome profiles at different stages of the decolonization process. Consistent with previous observations^17^, we noted that the decolonization time course was linked to an improvement in microbial diversity, with a significant increase in alpha diversity up to 2 months after CPE clearance (**Supplementary Figure 5A**). Nonetheless, intra-group divergence values remained high until clearance, suggesting substantial heterogeneity in trajectories during the CPE decolonization process (**Supplementary Figure 5B**). Correspondingly, we clustered microbiome profiles based on their Bray-Curtis dissimilarities to identify common “microbiome states” observed in decolonization trajectories (**Supplementary Note 1**). Coherence of the states was assessed based on training of machine learning models to predict state labels, where high mean AUC-ROC was achieved (AUC-ROC=0.95) pointing to predictive consistency. Linking these states based on temporal data for subjects, we further characterized commonly observed transitions between them (**Figure 2A**, **Supplementary Figure 6**). Interestingly, training of machine learning models also enabled prediction of the next state with reasonable performance (mean AUC-ROC=0.81), indicating that the transitions were predictable and not predominantly stochastic. Differential abundance analysis across states identified several important taxonomic signatures, including enrichment of pathobionts such as *K. pneumoniae*, *Enterococcus faecium*, and *E. coli* in low-diversity states L1 and L2, and the intermediate diversity state I3, enrichment of *Bifidobacterium longum* in L3, and enrichment of several commensal *Bacteroides* and *Bifidobacterium* species in the other states (**Figure 2B**, **Supplementary Figure 7**).

**Figure 2.**
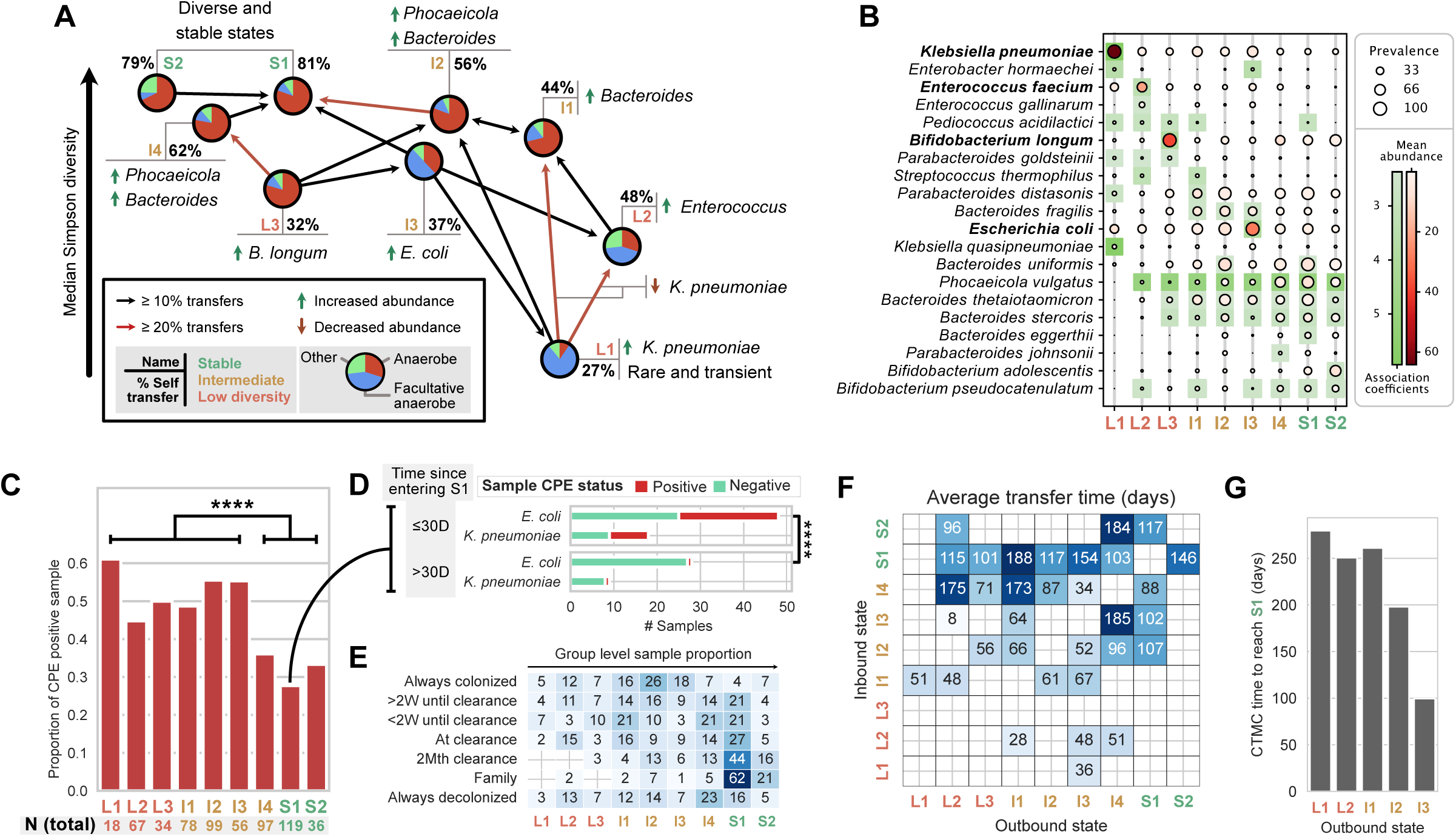
CPE decolonization follows gut microbiome recovery dynamics. **A**. Central recovery network obtained based on the species clustering from Bray-Curtis distances and subject longitudinal information. Each node represents a local state, with all nodes sorted along the y-axis by their average microbial diversity (Simpson index). Internal node coloring represents the proportion of anaerobic capabilities determined by state species abundance. Major outbound transitions from one state to another are displayed, while self-transfer rates are annotated near the state name. Major changes in species composition compared to the linked nodes are also indicated. **B**. Overview of the dominant species (abundance and prevalence) within each state, representing the union of the top 10 most abundant species across states. For each species, all state combinations were tested for differential abundance analysis, and the combination with the best coefficient was displayed with green squares. **C**. Proportion of CPE^+^ samples across states, without family members and negative index patients. Significance was obtained with a chi-square test of independence. **D**. For the two main CPE carriers, number of CPE^+^ and CPE^−^ samples (carrier abundance > 0.5%), before and after 30 days since the first sample reached the S1 state for the related subject. **E**. Proportion of the number of samples within each state for each subject group. **F**. Mean of per-subject maximum transfer time across states in days, with a minimum threshold of 4 transitions to be displayed. **G**. Time prediction (in days) to reach S1 obtained with a constrained continuous-time Markov chain (CTMC). For all subfigures, ∗, ∗∗, ∗∗∗ and ∗∗∗∗ denote p-value<0.05, 0.01, 0.001, and 0.0001, respectively.

Considering the network as a whole, we noted that states typically transitioned toward higher diversity states with a greater proportion of anaerobic species (**Figure 2A**). For example, one of the most prevalent trajectories starting at the low-diversity state L1 (enriched in *K. pneumoniae*, median abundance=46%), transitions through two intermediate states (I1 and I2) with higher diversity but low stability (>40% of transitions are to a different state at the next timepoint), until the high-diversity stable state S1 is reached (**Figure 2A**). Similarly, subjects starting at the *B. longum* enriched state L3 frequently transition to intermediate states I2, I3 or I4 before reaching the stable state S1, highlighting the distinct intermediate states observed across recovery trajectories.

The stable states S1 and S2 represent more than 80% of samples from family members of index subjects, and resemble *Bacteroides* and *Firmicutes* enriched enterotypes seen in the general population^64,65^ (**Supplementary Figure 8**; **Methods**). In contrast, low-diversity states appear to be enriched in *Candida* species (>30% prevalence in L2), while Archaea show a relatively similar distribution across states (**Supplementary Figure 9**). Comparing the proportion of microbial to human reads in our data, we observed a progressive increase from low-diversity to stable states (**Supplementary Figure 10A**,**B**). However, absolute abundance prediction did not show substantial variation across states, indicating that the differences between states may not be a function of large microbial biomass differences^66^ (**Supplementary Figure 10C**).

Annotating microbiome states with CPE colonization status, we noted that even though early state transitions can substantially impact the abundance of CPE species (e.g. *K. pneumoniae* median abundance decreases from >40% in L1 to <1.1% in L2 and I1), the corresponding proportion of CPE^+^ samples did not change as dramatically between these states (**Figure 2C**). In contrast, the stable states S1 and S2, and the intermediate state I4, exhibit a significant reduction in prevalence of CPE^+^ samples (>1.5×, χ^2^ p-value<10^−4^). Of note, an even stronger depletion of CPE^+^ samples is seen after being in the stable state S1 for >30 days (**Figure 2D**). Correspondingly, subjects who were in the always colonized group were more frequently found in the intermediate states I1, I2 and I3 (60% of samples, **Figure 2E**). These results point towards the importance of reaching a stable gut microbial profile (S1/S2, reminiscent of what is seen in the general population) to enable CPE decolonization.

Given the apparent importance of stable states for CPE decolonization, we further evaluated the time to reach them by averaging the transition period between each state pair (**Figure 2F**, **Methods**). This analysis revealed that transitioning from the *K. pneumoniae*-enriched state L1 to the stable state S1 (via intermediate states) took an average of 233 days (∼8 months). In contrast, transitioning from the *B. longum* enriched state L3 to S1 took only 101 days on average, highlighting that heterogeneity in initial states across subjects could be a key determining factor for decolonization time. We further employed a continuous-time Markov chain (CTMC) model to validate the estimated L1 → S1 transit time, arriving at a similar overall estimate (9 months; **Figure 2G**, **Methods**). This analysis also highlighted the potentially extended periods of time that could be spent transitioning between intermediate diversity states, after transitioning out of low-diversity states (**Figure 2F**,**G**). Together these results emphasize the role of microbiome states in defining heterogeneity in CPE decolonization trajectories across subjects, and the importance of transitioning out of intermediate states into stable microbiome states that associate strongly with CPE decolonization.

### Identification of a microbial guild enriched for *Blautia* species and associated with transition to stable microbiome states

To identify microbial species and functions that are essential for the transition from intermediate states to stable states, we started by conducting differential abundance analysis across these two groups of states. This analysis identified 27 species enriched in stable states (including 4 *Blautia* species) and 11 depleted species, with an apparent enrichment for primary carbohydrate degraders, lactate, and downstream butyrate producers in stable states (**Supplementary Figure 11**). Because the recovery network resolves specific trajectories, it can help reduce statistical noise introduced by global heterogeneity. We leveraged this by restricting our analysis to the primary *K. pneumoniae* decolonization trajectory (L1 → I1 → I2 → S1) to identify species co-abundance patterns that could point to important inhibitory interactions for decolonization (**Figure 3A**). This analysis uncovered a microbial guild of 24 species whose abundances are highly correlated with each other (**Figure 3B**), with some species showing significant negative correlations with pathobionts such as *K. pneumoniae* and *Enterococcus avium* (CCREPE q-value<0.05; **Figure 3A**).

**Figure 3.**
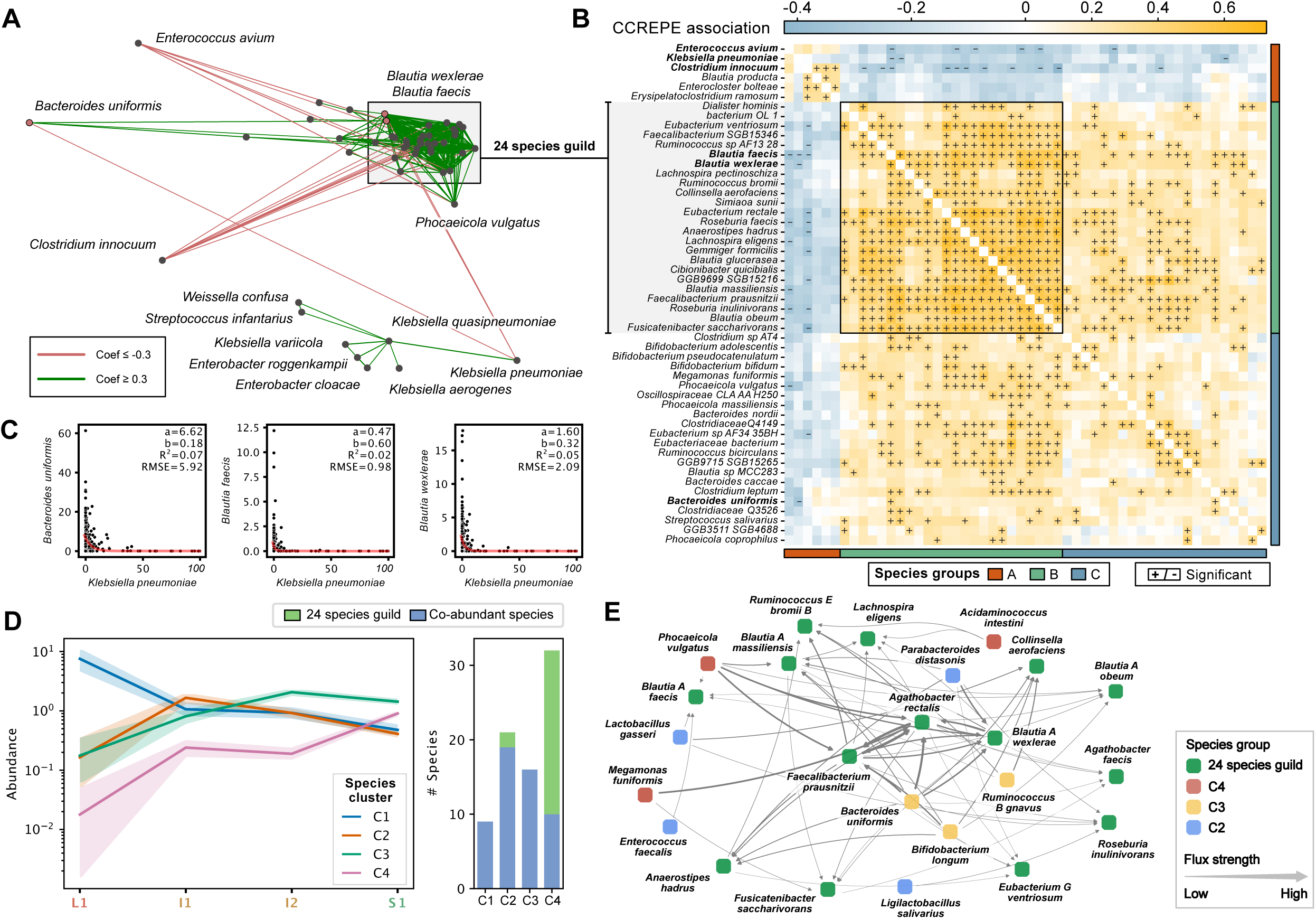
Identification of a 24-species guild associated with *K. pneumoniae* decolonization and stable states. **A**. Species co-abundance network displaying only species with a maximum of 2 edges with *K. pneumoniae*. The three species with a direct negative association with *K. pneumoniae* are represented with red nodes. Only associations with an absolute coefficient ≥ 0.3 and q-value < 0.05 were drawn. **B**. Heatmap representing all pairwise co-abundance associations for a representative subset of species from all associations obtained with a maximum of 2 edges with *B. faecis* or *B. wexlerae*, clustered using hierarchical clustering. Species were further manually grouped into 3 categories, colored accordingly on both axes. **C**. Scatterplots comparing *K. pneumoniae* abundance with the three negatively associated species with *K. pneumoniae*. Red lines represent an exponential model fit (*y* = *a* ⋅ *e*^−*bx*^) with their associated values annotated on the top right. **D**. Average abundance distribution of 4 defined species clusters along the L1 → S1 dynamic. Each cluster abundance line follows the mean species abundance across states, with overlays representing 95% confidence intervals. The right stacked bar plot shows the number of species in each species cluster, split by whether species are found in the 24-species guild or not. **E**. Metabolic model network displaying flux sum between the 24-species guild members and each of their top 5 providers.

Further examination of these co-abundance patterns identified a marked L-shaped correlation pattern, indicative of mutual exclusion between three species and *K. pneumoniae*: *Bacteroides uniformis* and two *Blautia* species (*B. faecis* and *B. wexlerae*; **Figure 3C**). Overall, the 24-species guild was enriched for species from the Firmicutes/Bacillota phylum, with 5 members from the *Blautia* genus (**Supplementary Figure 12A**), and prevalence and abundance patterns that are strongly enriched for stable microbiome states (**Supplementary Figure 12B**,**C**), consistent with the hypothesis that their late enrichment may help establish a stable microbiome state that contributes to CPE decolonization.

To further explore the temporal dynamics of the 24-species guild in relation to other key species in the main L1→S1 decolonization trajectory, the temporal profiles for all species were clustered together (**Figure 3D**, **Supplementary Table 3**; **Methods**). This clustering revealed a pattern of succession involving the enrichment of microbial species belonging to a cluster at distinct points in the decolonization trajectory (C1 followed by C2, C3 and C4; **Figure 3D**). The C1 cluster enriched in the low-diversity L1 state was composed of several opportunistic pathogens, particularly Enterobacterales (*Klebsiella*, *Escherichia*, *Proteus*) and *Enterococcus* species that rapidly decrease in abundance when transitioning to I1 and I2 (**Supplementary Figure 13**). In comparison, while C2 contains a few *Enterococcus* species, most of the members were diverse gut commensals, some of which might be adept as early colonizers (e.g. *Bacteroides thetaiotaomicron* and *Parabacteroides distasonis*^67,68^). Common genera seen in C3 include several *Alistipes* and *Bacteroides* species that serve as specialist protein and carbohydrate degraders (**Supplementary Figure 13**). Finally, C4 was found to contain several *Phocaeicola* (primary degraders) as well as *Blautia* (secondary degraders) species, many of which are key to the production of short-chain fatty acids (SCFAs) in the gut. Of note, nearly all members of the 24-species guild clustered within C4 (**Figure 3D**), consistent with its association with the transition from I2 to the stable state S1.

As many of the members of the 24-species guild were found to be more abundant only during the stable state S1, we assessed whether other gut species might be required in the establishment and growth of these species. To that end, we modelled the gut microbiome within different states using an abundance-informed metabolic framework^69^ (**Methods**) and found only a small difference in growth rate when comparing guild species growth with or without C2 and C3 members (average deviation = 0.005, **Supplementary Figure 14A**), suggesting relative independence of growth for those species. Focusing on the most important incoming flux interactions of the 24 species revealed a network mainly composed of species from the same group (C4), centred around *Faecalibacterium prausnitzii*, *Agathobacter rectalis* and *B. wexlerae* (**Figure 3E**), but also including three species from C3: *B. uniformis*, *Ruminococcus gnavus* and *B. longum*. These results globally support our co-abundance analysis in which several species were also found associated either directly or partially with the 24-species community.

To obtain insights into the potential functional role of this guild to promote CPE decolonization, we further analysed metabolite exchange fluxes and identified butyrate (with known inhibitory capabilities^70^) as the second largest net surplus SCFA after acetate (78 mmol·gDW^−1^·h^−1^, ∼13% of gross production; **Supplementary Figure 14B**). Additionally, butyrate was further identified as one of the 14 metabolites produced at significantly higher levels by members of the 24-species guild compared to other bacteria (**Supplementary Figure 14C**). These results support the hypothesis that *K. pneumoniae* inhibition in human hosts might be partially mediated by butyrate production (directly^70^ or indirectly^48^), with some members of the 24-species guild playing a central role in this process. Altogether, our results provide a strong candidate consortium linked to *K. pneumoniae* decolonization for experimental validation.

### Transition to stable states is associated with lower gut inflammation and related to microbial functions in *Blautia* species

To identify broader differences in microbial metabolism that distinguish low-diversity microbial states from intermediate and stable states, we systematically tested for significant pathway abundance differences across all state combinations (**Supplementary Table 4**, **Methods**). Focusing our attention on the pathway classes most associated with the I4, S1, and S2 states previously linked with CPE decolonization (**Figure 2C**), we found fermentation to butanoate among the strongest differences detected (q-value<0.05; **Supplementary Figure 15**, **Supplementary Table 4**), consistent with a role for butyrate in colonization resistance^70^. Interestingly, among the major SCFAs, only the butanoate-related pathways showed global enrichment in intermediate and stable states (**Figure 4A**, **Supplementary Table 4**). Propanoate biosynthesis pathways were enriched in the L1 state and associated with the abundance of *Klebsiella* species, while acetate and lactate biosynthesis pathways were more abundant in the L3 and L1 states and associated most strongly with *Limosilactobacillus* species (**Figure 4A**, **Supplementary Figure 16**). Globally, cross-state comparisons highlighted important state-specific pathways underlying SCFA production, with SCFA profiles associated with both beneficial and pathobiont species (**Supplementary Note 2**). Altogether, these results distinguish butyrate from the other major SCFAs, linking it specifically to the transition toward stable, high-diversity states.

**Figure 4.**
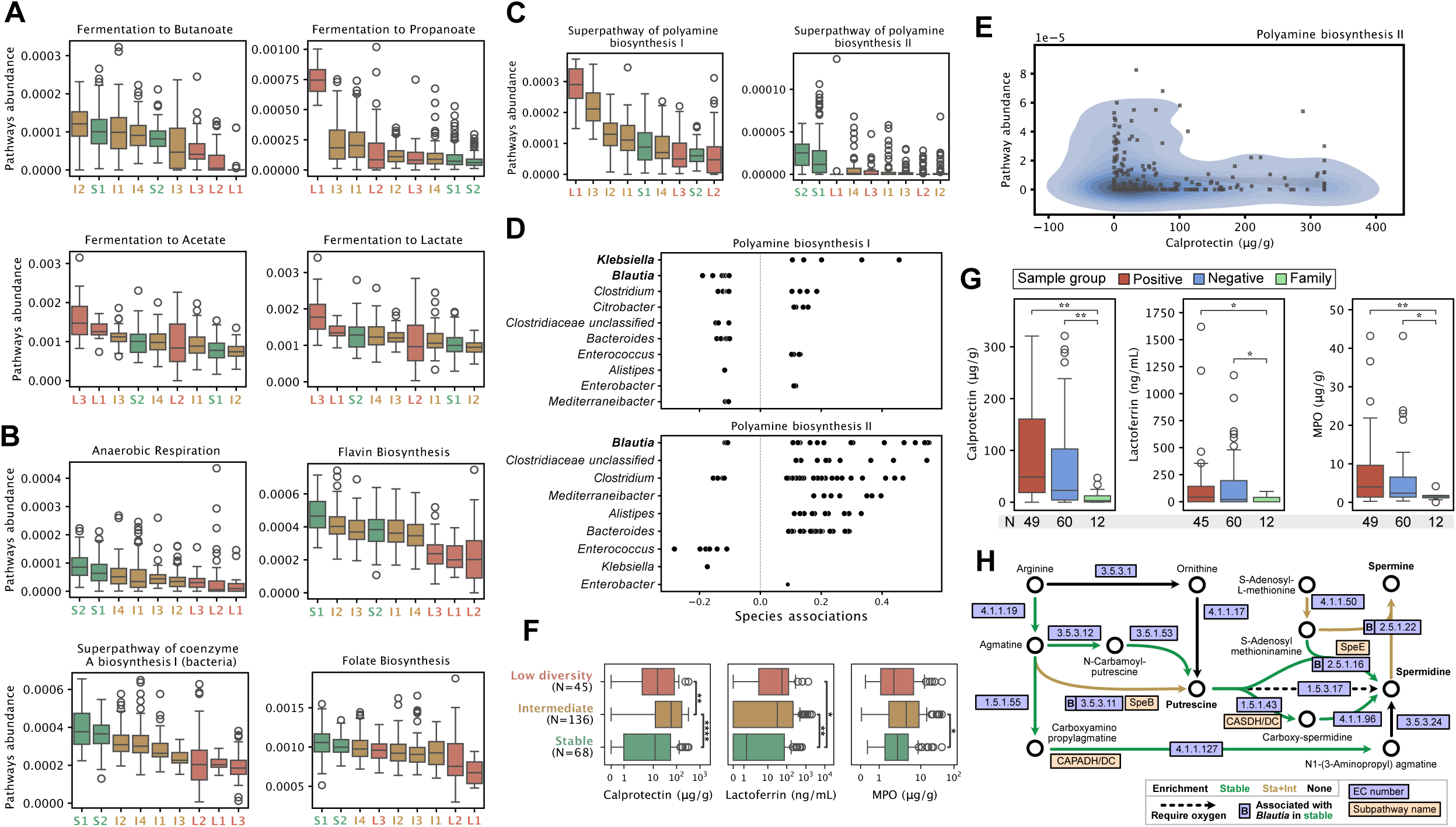
Recovery states show unique and shared functional signatures. **A, B,C**. Sample-wise pathways abundance distribution across states, sorted by mean abundance independently for a subset of selected pathways linked to (**A**) short-chain fatty acids, (**B**) pathways following gut microbiome recovery, and (**C**) polyamines production. Plots represent pathway classes at various level, each encompassing one or more sub-pathways, described in **Supplementary Table 5**. **D**. Species association with polyamine biosynthesis I and II, based on systematic Spearman correlations between pathway and species abundance. Only species with q-values (FDR-adjusted) ≤ 0.05 were retained and plotted according to their genus (y-axis) and correlation coefficient (x-axis). **E**. Comparison of polyamine II biosynthesis pathway abundance and calprotectin measurements, with its related kernel distribution (blue gradients). **F**. Inflammation level distribution across state groups within all 3 biomarkers (symlog scaled). **G**. Distribution of gut inflammation marker levels across various CPE status groups after state-wise subsampling. **H**. Schematic representation of polyamine metabolic pathway, annotated from copy-number results (**Supplementary** Figure 19). For all subfigures without specifically defined tests, significant differences across distributions were obtained using a Mann-Whitney U test with a two-sided alternative. ∗, ∗∗, ∗∗∗ and ∗∗∗∗ denote p−value<0.05, 0.01, 0.001, and 0.0001, respectively.

As expected, gut microbiome recovery to stable states is globally linked with increased abundance of anaerobic respiration pathways (**Figure 4B**). Several cofactor and vitamin metabolism pathways were also found to be strongly associated with stable and intermediate states, particularly B-vitamin-related including flavin (yielding vitamin B_2_), coenzyme A (derived from vitamin B_5_), folate (vitamin B_9_) and thiamine (vitamin B_1_; **Figure 4B**, **Supplementary Figure 17**). Strikingly, restricting to pathways enriched solely in the combined stable states identified only the polyamine biosynthesis II pathway (previously found as significantly enriched in CPE^−^ samples as well), with a significant fold-change relative to all intermediate and low-diversity states (>5×; **Figure 4C**, **Supplementary Table 4**). Several *Blautia* species (*B. faecis, B. wexlerae, B. glucerasea, B. massiliensis* and *B. obeum*) were found to be among the most correlated species associated with this pathway (**Figure 4D**, **Supplementary Table 6**). Given its potential role in modulating intestinal inflammatory processes^61–63,71^, we next correlated the abundance of this pathway with calprotectin levels, a commonly used marker for gut inflammation (**Figure 4E**, **Methods**). An L-shaped distribution was observed, similar to the inverse co-abundance relationship between *Blautia* species and *K. pneumoniae* (**Figure 3C**), with the top quartile of pathway abundance displaying markedly lower calprotectin levels than the remainder (median 15.1 vs 44.7 µg/g; 75th percentile 61.3 vs 129.7 µg/g). This result lends support to the hypothesis that bacterial polyamine production plays a role in reducing human gut inflammation *in vivo*. In contrast, polyamine biosynthesis pathway I was found enriched in unstable states, displayed higher calprotectin levels at higher abundance (median 44.7 vs 32.2 µg/g; 75th percentile 151.3 vs 112.2 µg/g), and was mostly linked to *Klebsiella* species (**Figure 4C**,**D**). Of note, this pathway is differentiated from its counterpart by the inclusion of cadaverine production, a polyamine previously reported to have a pro-inflammatory effect^71^, providing another mechanistic hypothesis for the link between enriched *K. pneumoniae* abundances in the gut and inflammation.

Globally, levels of inflammation markers were lower in stable states compared to intermediate and low-diversity states (**Figure 4F**). This difference held for all three measured biomarkers (calprotectin, lactoferrin, and myeloperoxidase (MPO)), but with substantial variability across states when considered independently (**Supplementary Figure 18**). Intriguingly, low-diversity states also showed significantly lower levels of calprotectin relative to intermediate states, while exhibiting higher levels of lactoferrin compared to stable states. Lactoferrin concentration levels have been linked to modulation of natural killer (NK) cell activity^72,73^, facilitating recognition of *K. pneumoniae* through its outer membrane protein^74^, which may explain its enrichment in the *K. pneumoniae*-enriched state L1. Machine learning-based prediction of gut inflammation marker levels using both taxonomic and demographic data as features demonstrated notable performance (AUC-ROC>0.8; **Supplementary Note 3**) with substantial contributions from age as a feature, consistent with an inflammaging pattern^75,76^. Inflammation marker levels were also higher in CPE⁺ and CPE⁻ samples relative to family members (**Figure 4G**), in alignment with previous observations^17,49^.

To resolve the enzymatic basis of enriched pathways in stable states, we assembled metagenomes across all samples and screened contigs against 72 KOfam profiles covering the core reactions for butyrate and polyamine biosynthesis (**Supplementary Table 7**,**8**, **Methods**). Among butyrate metabolism-associated genes, enzymes converting acetoacetyl-CoA to butanoyl-CoA showed the highest enrichment, most notably in S2 (**Supplementary Figure 19A**,**B**). Among polyamine genes, putrescine- and spermidine-associated enzymes were enriched, while spermine-associated enzymes were not (**Figure 4H**, **Supplementary Figure 19A**). In contrast, cadaverine-associated enzymes were detected across all states, including low-diversity ones, consistent with earlier findings (**Figure 4C**,**D**). Enzymes for L-arginine biosynthesis, the precursor for agmatine which is then catabolized to putrescine, were also broadly enriched in stable states (**Supplementary Figure 19A**,**B**). Interestingly, alongside the classical SpeE route and the alternate CASDH-CASDC route, two CAPADH-CAPADC pathway enzymes^77^ showed increased copy numbers, while the enzyme for the last step in this pathway was mostly absent in our genomes, suggesting that there could be genetic or enzymatic variations for this route.

To attribute metabolite production to specific taxa, we inferred taxonomy for each bin and contig (**Methods**), revealing *Blautia*, *Bacteroides*, *Parabacteroides* and *Phocaeicola* species as the principal carriers of putrescine and spermidine biosynthesis genes (**Supplementary Figure 19C**). Interestingly, *Blautia* is the main identifiable contributor to the SpeB and SpeE route, alongside *Roseburia* species. The three species *B. wexlerae*, *B. uniformis* and *Parabacteroides distasonis* were found to be among the most important carriers of putrescine and spermidine synthesis genes (**Supplementary Figure 19D**), among which two were found to be strongly negatively associated with *K. pneumoniae* abundance (**Figure 3A**,**C**). These results indicate that spermidine production via putrescine, and not spermine, potentially represents a core functional signature in stable human microbiomes alongside butyrate production, with *Blautia* species likely playing a predominant role. Altogether, these results pinpoint butyrate and polyamine metabolism as candidate key joint modulators of the interplay between microbiome stability and host inflammation, facilitating CPE decolonization.

### Validation and generalization of microbiome state associations in global cohorts

Based on the observation that subjects and samples without CPE colonization were represented across the microbiome states identified in this study (**Figure 2E**), we hypothesized that these states might be observed in other cohorts as well and could more broadly capture recovery dynamics after gut microbiome perturbations. To test this hypothesis, we expanded our current samples with metagenomic sequencing data from 13 additional cohorts^37,38,40,41,47,76,78–84^ combining longitudinal and cross-sectional sample collection, which were selected and consistently reprocessed to obtain 4,834 metagenomic profiles from 1,268 subjects in total (**Figure 5A**, **Supplementary Table 9**,**10**, **Methods**). These cohorts were selected to cover a wide range of geographic locations (10 countries from 3 continents), age groups, and included healthy subjects (e.g. SPMP^82^), individuals taking antibiotics, as well as subjects with inflammatory bowel diseases (PRISM^81^ and HMP2^47^). To extend the annotation of low-diversity, intermediate, and stable states to these additional profiles, a label propagation strategy with high reproducibility was applied (>99%; **Methods**).

**Figure 5.**
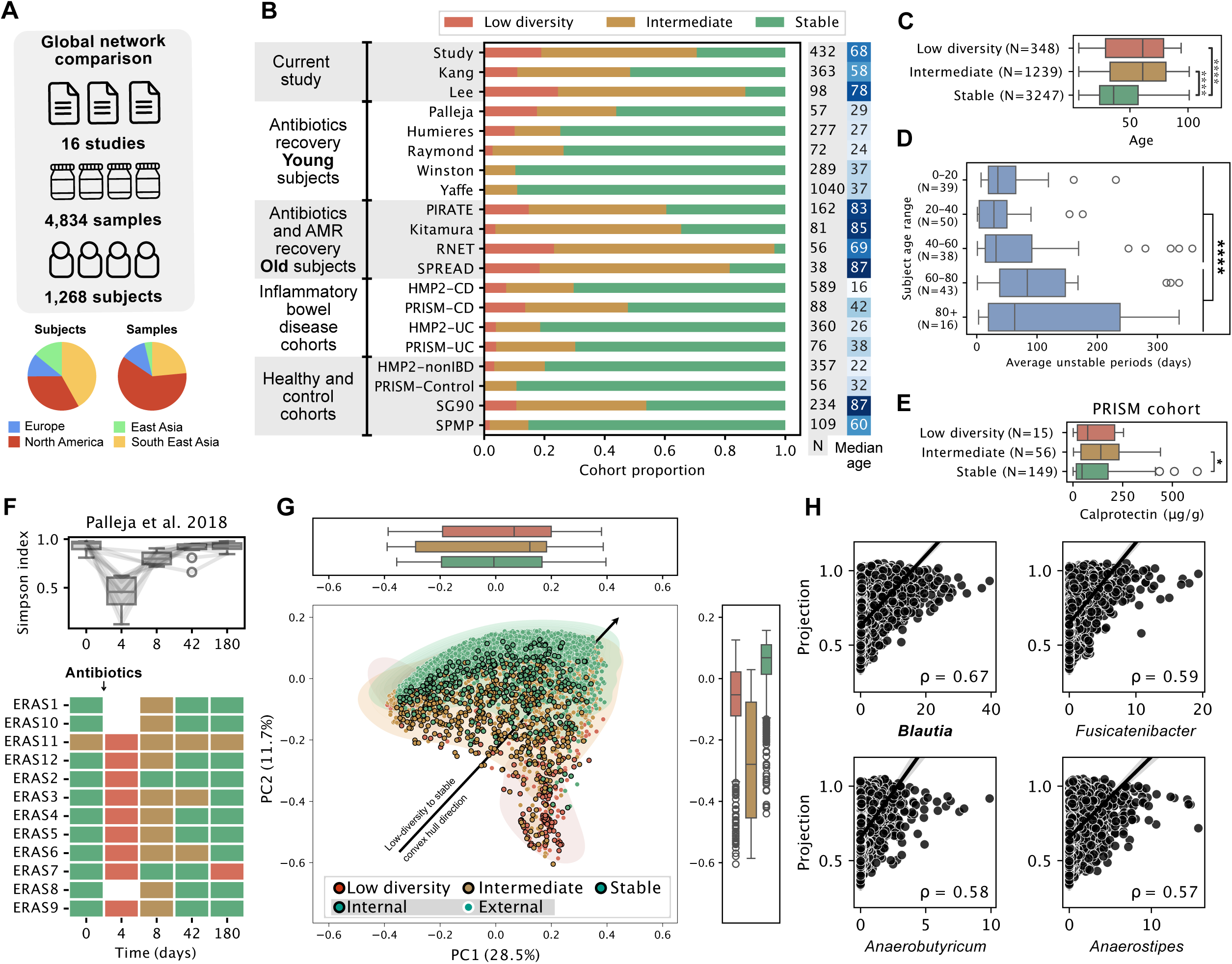
Global recovery dynamics patterns can be found across 16 independent metagenomic studies. **A**. (Top) Total number of studies, samples, and subjects in the final dataset, including initial cohorts. (Bottom) Pie charts representing the proportion of samples and subjects for each covered continent. **B**. Proportion of samples found in each of the three groups, per cohort. Numbers on the right represent the total number of samples within each cohort (grey background) and a heatmap of the median age within each cohort (blue). **C**. Age distribution across the three main groups for all cohorts. **D**. Distribution of unstable time periods across increasing age range. **E**. Calprotectin level distribution between groups within the PRISM cohort. **F**. (Top) Simpson index (samples alpha-diversity) distribution across the different time points of the Palleja study. Grey lines link subjects’ consecutive samples. (Bottom) Sample assignment for each sample at a specific time point. Color scheme follows other graphs. **G**. PCoA of the generalized unifrac distances across all samples, colored based on their assignment to either low-diverse, intermediate, or stable groups. Samples from the initial three cohorts are labeled as “internal”. The arrow indicates the direction from low-diverse to stable samples, based on the convex hull centers of their respective samples. **H**. Correlation between sample summed abundance for a given genus and its projected value along the low-diverse to stable direction represented in Figure 5G. Only the 4 genera with the best correlation coefficient (Spearman) are displayed, with their corresponding coefficients. Black lines represent a regression model fit with a 95% confidence interval overlay. For all boxplots, each combination was assessed for statistical significance with Mann-Whitney U tests (two-sided alternative). For all subfigures, ∗, ∗∗, ∗∗∗ and ∗∗∗∗ denote p-value<0.05, 0.01, 0.001, and 0.0001, respectively.

Based on these annotations, we noted that although uncommon, low-diversity and intermediate states were also represented in younger healthy populations (10-20% of samples), but remained particularly enriched in elderly subjects (>3.5× in SG90 relative to SPMP; **Figure 5B**,**C**). This pattern was also replicated in cohorts with subjects taking antibiotics; younger subjects (median age <40) had >20% of samples in low-diversity and intermediate states, whereas older subjects were even more enriched in them (>70% on average, Fisher’s exact test, p-value<0.05; **Figure 5B**). In addition, older subjects (over 60 years old) showed greater enrichment for longer consecutive periods of unstable states compared to younger subjects (Mann-Whitney U test, p-value<0.0001; **Figure 5D**). The presence of low-diversity and intermediate states was also detected in IBD cohorts at an elevated rate compared to healthy populations (up to 4.5×), despite these subjects being relatively younger (median age 16 to 42; **Figure 5B**). Leveraging the availability of data for inflammation markers in some datasets, we again observed higher inflammation levels in intermediate microbiome states, supporting the association between inflammation and microbiome recovery trajectories (**Figure 5E**). Taken together, these results suggest that low-diversity and intermediate states could broadly represent a signature of gut microbiome perturbation and recovery, particularly in elderly subjects and those with IBD.

Leveraging the longitudinal information available from the cohorts, we next assessed whether transitions between microbial states resembled the patterns seen in CPE decolonization (**Methods**). We first confirmed that subjects with strong antibiotic-induced perturbations to microbiome diversity exhibited a shift to low-diversity and intermediate states (**Figure 5F**). We then noted that states that were considered stable in our CPE cohorts also maintained this property in the new cohorts (88% remain in the same state at the next timepoint), while intermediate and low-diversity states showed higher propensity to switch states (42% and 58%, respectively, Fisher’s exact test, q-values<0.05; **Supplementary Figure 20A**). In addition, the transition matrix had a characteristic “upper diagonal” pattern where subjects typically transition from low-diversity to intermediate and stable states. Interestingly, antibiotic-treated patients with microbiomes in low-diversity or intermediate states during baseline were much more likely to have similar states after treatment (50% and 83%, respectively; Fisher’s exact test p-value<0.05), and correspondingly remained in non-stable states during recovery (**Supplementary Figure 20B**). Additionally, Crohn’s disease (CD) patients were more likely to be seen in non-stable states compared to ulcerative colitis (UC) patients, consistent with CD being generally more severe than UC (**Supplementary Figure 20C**). These results indicate that the general dynamics of CPE decolonization states are shared and might be representative of microbiome recovery processes in other conditions as well.

To identify global microbial markers linked to stable states, we ran a differential abundance analysis between stable and intermediate states, which highlighted an enrichment of key SCFA producers such as *F. prausnitzii*, as well as strong depletion of *Akkermansia muciniphila,* which is instead enriched in intermediate states, consistent with a transient, precursor role during microbiome recovery^85^ (**Supplementary Figure 21**, **Supplementary Table 11**). We then evaluated if the microbial species previously associated with transition to stable states were also relevant beyond CPE decolonization cohorts. Specifically, the relative abundances of the 24-species guild were compared between low-diversity, intermediate and stable microbial states, with significant differential abundance signatures detected in 14 out of 16 cohorts (Mann-Whitney p-value<0.05; **Supplementary Figure 22**). Furthermore, microbiome profiles for all samples were visualized together in a PCoA plot revealing a central axis of variation from low-diversity to intermediate and stable states (**Figure 5G**, **Methods**). Systematic correlation analyses of taxonomic abundances with this principal axis identified *Blautia* species as the most positively correlated (Spearman ρ=0.67), as well as several other genera associated with SCFA production^86,87^ (e.g. *Fusicatenibacter*, *Anaerobutyricum*, *Anaerostipes,* and *Dorea*; **Figure 5H**). Stratifying samples by their position along this axis recapitulated the functional and inflammatory trends previously observed (**Supplementary Figure 23**). Overall, these observations support the generalization of our network view of broader recovery processes in the human gut microbiome. Importantly, intermediate states are characterized globally by higher inflammation, suggesting that host inflammation may broadly affect various gut microbiome related medical conditions.

## Discussion

We describe here a detailed metagenomic characterization of gut microbiome recovery dynamics linked to CPE decolonization, comprising several trajectories with substantial intersubject variability (**Figure 2A**). From a technical perspective, our work captures the important benefits of longitudinal sampling to obtain an ecological perspective when working with clinical microbial samples. Critically, while intermediate states involve the colonization of diverse anaerobic species, only stable and I4 states are associated with a reduced prevalence of CPE colonization (**Figure 2C**). Conversely, intermediate states display enrichment of subjects with longer-term CPE colonization, and higher levels of gut inflammation markers (**Figure 4F**, **Figure 5E**).

These results substantially expand our understanding of the CPE decolonization process, indicating that CPE clearance and resilience in humans are directly linked to the complete recovery of the gut microbiome, itself modulated by host gut inflammation states. In that frame, the elderly represent a particularly vulnerable population due to higher gut inflammation marker levels^75^, as is also supported by our data (**Supplementary Note 3**). Importantly, our cross-cohort analysis points to a globally increased prevalence of intermediate states within older subjects (**Figure 5C**,**D**), even when considering healthy cohorts (SG90 vs SPMP; **Figure 5B**), suggesting that elderly microbiome configurations can potentially be more permissive to pathobiont colonization, even in relatively healthy ageing populations. In that context, strategies enabling reduced gut inflammation may be essential to pre-emptively foster gut microbiome states that provide better stability and colonization resistance. Additionally, identifying the various host and behavioural factors (e.g., diet or medication) that can influence gut microbiome recovery will be critical, as these could provide alternate strategies to promote healthy ageing^88,89^.

We hypothesize that our approach to distinguish different microbial state trajectories helps reduce statistical noise, relative to approaches that compare cross-sectionally defined heterogeneous mixtures of microbial states distinguished by clinical phenotypes. This is highlighted by our analysis that leverages a network-based view of microbiome states to identify a microbial guild associated with *K. pneumoniae* decolonization, defined by several bacteria from the Bacillota phylum and specifically from *Blautia* species (**Figure 3A-C**). Network-guided analysis of the metabolic pathways enabled the identification of a key signature of putrescine and spermidine polyamine production in stable states, which was further linked to *Blautia* species and stable communities (**Figure 4C-F, H**). This result is further supported by our initial observation linking *Blautia* abundance with CPE^−^ samples when family members were considered (**Figure 1C**), as well as the strong association between polyamine pathway abundance and CPE^−^ samples (**Figure 1E**). Several studies have described the important role of these polyamines in mouse models, regulating host cell inflammation and enhancing the intestinal barrier^90–93^. Our data supports this view with a sharp L-shaped distribution when comparing polyamine pathway abundance with faecal calprotectin levels (**Figure 4E**). Interestingly, a previous study demonstrated a substantial role for *Blautia wexlerae* in reducing inflammation in adipose tissue^94^, with the putrescine precursor L-ornithine being among the most abundantly secreted metabolites. Nonetheless, no direct anti-inflammatory activity was observed and polyamines fell outside the targeted panel in the study, leaving its role as a putrescine precursor unexamined. As such, our results suggest a bidirectional interplay between microbial ecology and gut inflammation in human hosts, in which an inflamed gut lumen limits access to stable states, which in turn could be modulated by bacterial polyamine production with *Blautia* species playing a central role.

Our results also point towards microbial butyrate synthesis in stable and intermediate states (**Figure 4A**), which is among the pathways with strongest association with CPE^−^ states (**Supplementary Figure 15**). Butyrate has repeatedly been linked with beneficial outcomes^95^, notably by driving colonocyte PPAR-γ signalling toward β-oxidation, which consumes oxygen and maintains luminal hypoxia, ultimately creating unfavourable conditions for the growth of facultative anaerobes such as Enterobacteriaceae species^48^. Interestingly, the abundance of the butyrate pathway was high in most intermediate states (**Figure 4A**), which exhibit prevalence of CPE^+^ microbiomes at a similar proportion to low-diversity states (**Figure 2C**), indicating that butyrate production alone might not be sufficient to drive CPE clearance in the human gut. This observation can be directly linked to previous results in mouse models, in which host inflammation can actively impair PPAR-γ signalling, locking the microbiome in an oxygenated state^48^ to favour continued pathogen colonization^96^. Our work supports a similar mechanism in the human gut and further expands this to a global ecological framework where bacterial polyamine production modulates host inflammation, enabling butyrate’s role in the deoxygenation of the gut lumen, favouring the establishment of stable states, and ultimately reducing the competitive advantage of facultative anaerobes.

*Blautia* species lack butyrate fermentation genes but were shown to substantially enhance the growth of butyrate producers^94^, which could explain the weak association between the abundance of butyrate synthesis pathways and *Blautia* species in our dataset (**Supplementary Figure 16**). Nonetheless, the 24-species guild contains established butyrate producers, such as *Faecalibacterium prausnitzii* and *Eubacterium rectale,* with strong co-abundance association with *Blautia* species (**Figure 3B**), and butyrate was among the most guild-associated metabolites in our metabolic model (**Supplementary Figure 14**), suggesting that corresponding producers might jointly enable stability of the gut microbiome through incorporation of the guild.

Complete decolonization is nonetheless likely to require additional mechanisms, such as nutrient competition, that may depend on several complementary species^21^ with independent but cumulative decolonization roles. *Blautia* was the predominant genus in a consortium tested for *K. pneumoniae* decolonization in mice^26^, with a potential function to suppress *K. pneumoniae* via gluconate competition, but it was not found to be essential for decolonization. Interestingly, this consortium was also found to reduce calprotectin levels in the gut and showed strong decolonization capability in *IL10*^−/−^ mice. In the same study, *Blautia* was also found to be among the most abundant species in ulcerative colitis patients without an active flare-up, but its functional role in this context remained uncharacterized. Independently, *Blautia* was found to be strongly negatively correlated with *Clostridioides difficile* abundance in colitis patients and linked to reduced inflammation in mice, but without the ability to inhibit *C. difficile* on its own^97^. Together, these observations support a model in which *Blautia* species contribute to a host-dependent component of decolonization, becoming limiting only when gut inflammation is present. Quantifying host gut inflammation is therefore indicated as an important feature for designing pathogen decolonization strategies.

Extending our microbiome recovery network to metagenomic samples from 16 independent and geographically diverse cohorts enabled global generalization of our framework to different microbial and host backgrounds (**Figure 5A-F**), with *Blautia* once again emerging as a shared signature (**Figure 5G**,**H**). Within these cohorts, low-diversity assignments resolved into a wide range of distinct sub-states (**Supplementary Note 4**). How these sub-configurations map onto recovery remains to be established, and some may prove to mark favourable starting points, as seen for the *B. longum* enriched state L3, which reached S1 faster than other low-diversity states (**Figure 2F**).

Several directions of investigation could enrich our current work. Firstly, our trajectory analysis currently relies on discretizing what is fundamentally a continuous process (**Supplementary Note 1**), and new methods are likely to improve on this, focusing either on more fine-grained longitudinal analysis^98,99^ or alternate approaches to model microbiome dynamics^100^. More extensive datasets and newer approaches disentangling inter- and intra-species variability will also be critical. Our data demonstrates substantial diversity among *Blautia* species across states and recovery outcomes, prompting the need to carefully characterize each member’s strain-level contribution in the future (**Supplementary Note 5**). Conversely, preliminary results suggest strain-level differences in *K. pneumoniae* across recovery states (**Supplementary Note 5**), that could potentially be investigated directly from future metagenomic studies leveraging high-quality long-read sequencing data^101^.

From a clinical perspective, our results support the development of new data-driven strategies for antibiotic use, for example, to avoid the destruction of key microbial flora for CPE^+^ subjects within intermediate states. As such, state assignment could be incorporated into the microbiome disruption index (MDI)^12,30^, for which microbiome state prediction models developed in this study could be used. In parallel, our 24-species guild represents a promising consortium for enabling stability and long-term microbiome resilience in individuals. Our guild was found at high abundance in stable states across all cohorts (**Supplementary Figure 22**), indicating that its establishment may generalize across ethnicities and populations. This approach would rely on further characterization and validation of polyamine production by *Blautia* species, as well as its effect in dampening host inflammation *in vivo*. Importantly, stable states, especially S2, were also associated with a global decrease in the prevalence of different classes of AMR genes across diverse gut microbiomes (**Supplementary Note 6**), suggesting that such a strategy could support AMR decolonization and reduce transmission beyond CPE species.

Nonetheless, the ability of the 24-species guild to engraft within low-diversity and intermediate states remains to be established, and might require prior colonization of pioneer species. Our network model highlights the importance of intermediate states in transitioning from states with low diversity and high abundance of pathobionts. Whether this happens spontaneously or requires specific early colonizers is not clear. Interestingly, our recovery network view also captured a unique trajectory starting from a low-diversity state enriched for *Bifidobacterium longum* (L3 → I4 → S1; **Figure 2A**), with substantially faster recovery compared to other low-diversity states (**Figure 2F**). This observation suggests that colonization by probiotic species may facilitate improved recovery and distinct recovery dynamics. In previous work, we showed that short-term microbiome recovery after antibiotic treatment is associated with carbohydrate-degrading species that can hasten recovery through cross-feeding interactions in mice^44^. Such strategies will also depend on a careful consideration of other factors known to influence gut microbiome recovery, such as diet^102^ and medication^103^, especially within elderly populations.

## Data availability

Paired-end sequencing data are available on ENA under project ID PRJEB113070. Taxonomic profiles for all 4,834 microbiomes are available on Figshare under project ID CaPEs_2/275889.

## Acknowledgements

The authors thank Prof. Gan Yunn Hwen from the National University of Singapore for her feedback on results from this study and Dr. Anand Kumar Andiappan for his help in conducting ELISA experiments. This work was supported by a National Medical Research Council (NMRC) Competitive Research Grant (MOH-001706-01) to Dr. Kalisvar Marimuthu. Niranjan Nagarajan was supported by a National Research Foundation Investigatorship grant (NRFI09-0015) and a National Medical Research Council Open Fund Large Collaborative Grant (23-0614). Jean-Sebastien Gounot was supported by grant no. MOH-000213 and a National Medical Research Council Clinical Scientist Individual Research grant (CIRG22jul-0023) to Prof. David Chien Lye. This work was supported by the A*STAR Computational Resource Centre through the use of its high performance facilities. This research was also supported by the NMRC Clinician Scientist Award – Senior Investigator (MOH-001763), NMRC Clinician Scientist Individual Research Grants (MOH-001846) and NMRC Collaborative Grant: Collaborative Solutions Targeting Antimicrobial Resistance Threats in Health Systems (CoSTAR-HS; CG21APR2005).

## Author contributions

NN, OTN, KM conceived the study. JSG and NN designed the experiments. JSG led the project, produced all bioinformatic analyses and wrote the initial draft. YYO, JYT, CP conducted the ELISA experiments. JYC, SQDL and VK contributed to sample processing and laboratory testing. JSG and NN wrote the final version of the paper with inputs from OTN and KM.

## Methods

### Subject recruitment and characterization of colonization status

Subjects were recruited as part of the “Household transmission of carbapenemase-producing *Enterobacteriaceae* in Singapore” study. Informed consent was obtained from all subjects, and associated protocols for the study were approved by the Domain Specific Review Board and A*STAR Institutional Review Board (IRB reference numbers: DSRB 2019/00794 and A*STAR 2024-093). Stool samples were subjected to GeneXpert PCR (Cepheid) with Xpert Carba-R assays covering the main carbapenemases (*bla*_OXA-48_, *bla*_NDM,_ *bla*_KPC,_ *bla*_IMP,_ *bla*_VIM_), which were previously validated for carbapenemase detection^50^. All stool samples were also plated onto a ChromID Carba-SMART agar plate and incubated overnight. For plates with observable colonies, morphologically distinct colonies were picked and further characterized by MALDI-TOF mass spectrometry (Bruker). Discrepant stool GeneXpert PCR and culture results were resolved through colony GeneXpert PCR to establish CPE colonization status^104^. Family members and CPE negative hospitalized patients were invited to join the study following a similar protocol to provide appropriate control cohorts. Stools were collected upon subject availability during a 48-week period after recruitment: at day 0, day 3, day 7, at discharge, then each week for 5 weeks until week 6, once at week 12, and finally every 12 weeks until week 48.

### Construction and sequencing of metagenomic libraries

CPE colonization results enabled the identification of subject groups with variable decolonization trajectories to guide the targeted selection of a set of samples that cover each subject’s dynamics (**Supplementary Figure 1**): Samples were selected to cover the start, middle, and end of each colonization or decolonization period for each subject, with a few manual selections to accommodate stool sample availability and samples of particular interest. Stool DNA was extracted using the QIAGEN PowerFecal Pro kit according to the manufacturer’s instructions. Selected DNA samples were assessed using TapeStation gDNA ScreenTape along with fluorescence-based quantification (QuantiFluor dsDNA System) before shotgun metagenomics library construction with TruSeq Nano DNA (350 bp) kit. Library sizes were verified using the D1000 ScreenTape (Agilent Technologies) and quantified with KAPA qPCR before being sequenced on the NovaSeq X platform, producing an average of >13 million paired-reads (2×151bp) per sample, corresponding to an average of 4 Gbp (range 2.52-6.3).

### Pre-processing of reads and taxonomic analysis

Reads from libraries sequenced as part of this study, as well as those from a previous longitudinal study with similar CPE colonization determination protocol^17^, and a cross-sectional cohort of CPE-colonized subjects in Korea^18^ were analysed together for a total of 893 metagenomic libraries from 286 subjects. Reads were first quality-filtered with fastp^105^ (v.0.23.4) with default options before human read decontamination using HoCoRT^106^ (v.1.2.2) with default options and HISAT2 mapping against a concatenation of two telomere-to-telomere human reference genomes (chm13^107^ v.2.0 and CN1^108^ v.1.0). Taxonomic profiling of the remaining reads was conducted with MetaPhlAn^109^ (v.4.1.1) with the embedded database (mpa vJun23 CHOCOPhlAnSGB 202403) and unclassified estimation enabled. Taxonomic profiles were further batch-effect corrected using MMUPHin’s^52^ (v.1.18.1) adjust_batch function following the authors’ guideline, including CPE sample status as a covariate. PERMANOVA testing for residual batch effects was calculated with the adonis2 function based on Bray-Curtis distances generated by the vegdist function (vegan package, v.2.7-2).

### Calculation of diversity indices and construction of the microbiome recovery network

Scikit-bio^110^ (v.0.6.2) was used to recalculate Bray-Curtis distances, along with Shannon and Simpson alpha diversity indices and related principal coordinates analysis (PCoA) values. A Bray-Curtis distance matrix was used for an initial hierarchical agglomerative clustering with complete linkage based on SciPy^111^ (v.1.14.1). A sequentially increasing number of flat clusters was further evaluated based on this initial linkage matrix (from 2 to 19), using the fcluster function from SciPy with the maxclust criterion to identify a defined number of clusters by minimizing intra-cluster cophenetic distances. For each cluster count, a mean silhouette score was calculated with scikit-learn^112^ (v.1.5.2), highlighting a local stability index inflection point at 9 clusters (or states) with a higher mean silhouette score (see **Supplementary Note 1**). For each subject, samples were sorted by collection date and used to define intra- and inter-state transfer rates. Samples from Lee et al.^18^ were excluded for determining edges in the temporal network as they lack longitudinal information. Edges were computed based on the number of transitions observed between states in consecutive timepoints of each subject, normalized as the percentage of all transitions originating from the outbound state. Oxygen tolerance levels for each state were defined based on annotation of prevalent species in the BacDive database^113^ (n=222; >5% prevalence in a state, based on a 0.5% relative abundance threshold).

### Differential abundance analysis and enterotyping

Batch-controlled multivariable analysis (**Figure 1B**) was performed with MMUPHin’s^52^ (v.1.18.1) ‘lm_meta’ function with gender and age as covariates. As MMUPHin does not yet allow the inclusion of covariates found only in a subset of batches, species-specific differential abundance analyses (**Figure 1C**) were conducted with MaAsLin2^114^ (v.1.18.0) with the CPLM analysis method, CPE status (CPE^+^, CPE^−^, Family), gender, age, ethnicity, and antibiotic use as additional fixed effects, and subject IDs as a random effect. Batch-effect corrected taxonomic abundance profiles produced by MMUPHin were provided to MaAsLin to minimize batch effects. Samples were defined as “enriched” for a species (*E. coli* or *K. pneumoniae*) if the species abundance was greater than or equal to 1% and the sample was defined as CPE^+^. Only results with q-values (BH-adjusted) ≤ 0.05 were retained for all analyses.

Differential abundance analysis across states (**Figure 2B**) was performed with MaAsLin3^115^ (v.0.99.18) with TSS normalization, log transform, and the following formula: “∼ State + Gender + Age + Ethnicity + Antibiotic + (1|Subject.ID)”, with Chinese ethnicity, antibiotic-positive and state I2 set as reference levels. To test which group of states collectively displays the highest abundance signature for a given species, we built a contrast matrix that balances out state coefficients and leverages the ‘maaslin_contrast_test’ function to test all contrast values for all species. For each species, the state combination with the highest absolute coefficient value was retained. To limit computational resources, pairwise multivariable analyses estimating which species differ significantly between two states (**Supplementary Figure 7**) were carried out for each pair of states using MaAsLin2^114^ (v.1.18.0) with the CPLM analysis method and the same model specification as above. Only results with q-values (Benjamini-Hochberg-adjusted) ≤0.05 were retained for all differential abundance analyses. Sample enterotyping was performed leveraging a recently developed machine learning-based method^65^ (https://github.com/grp-bork/enterotyper, initial commit) with a fuzzy clustering model pre-trained on 3 enterotypes. Of note, the input dataset was produced with a different CHOCOPhlAn SGB database than the one used to train the model (202103), but with limited observed discrepancies in taxon nomenclature between the two.

### Machine learning predictions

All machine learning predictions were carried out with the Scikit-learn library (v.1.7.2) using its Random Forest Classifier implementation. Categorical variables were one-hot encoded, and abundance values were normalized using total sum scaling (TSS). For models predicting CPE colonization status, samples from subjects in the always-colonized group were assigned to the same training or test fold using metadata routing provided by the scikit-learn library (and similarly for samples from the same subjects when building state-coherence and next-state models). Models were trained using a nested, class-wise, stratified K-Fold cross-validation approach, with a randomized hyperparameter search and 3 and 5 inner and outer folds, respectively. For other models, we employed the Synthetic Minority Over-sampling Technique (SMOTE) to up-sample minority-class instances^116^ as implemented in the Imbalanced-learn library (v.0.14.0), and increased the number of inner and outer folds to 5 and 10 folds respectively, to accommodate the larger sample size, with each fold repeated twice.

### Time distance matrix and CTMC model

To produce the average time delta matrix, samples were sorted by time of collection, and only samples that entered a new state were retained. The maximum time delta between each state within each subject was calculated and averaged to generate the matrix. We further leveraged a Continuous-Time Markov Chain (CTMC) model provided in the msm library^117^ (v.1.8.2) constraining our model to the following nodes and (directions): L1 (L1, L2, I1, I2), L2 (L2, I1, I3), I1 (I1, I2), I2 (I2, I1, S1), I3 (I3, S1), S1 (S1). More lenient models with all states led to failed optimizations with unreliable results. Expected time to reach S1 was determined using the efpt.msm method.

### Co-abundance network analysis

The L1 → S1 trajectory co-abundance network was computed based on abundance profiles from samples found in L1, I1, I2, and S1 states with an initial construction using NetCoMi^118^ (v.1.2.0). To limit computational requirements, only species with TSS normalized abundance values equal to or greater than 5% were used. Associations were calculated using CCREPE^119^ (v.1.40.0) with Spearman correlation as the measurement function. The network was further analysed with normDeg set to False and a fast greedy clustering algorithm. Network values were further filtered and plotted with the NetworkX library^120^ (v.3.4.2). Only edges with an absolute coefficient ≥0.3, and q-value<0.05 were kept. All nodes (species) with a distance of up to 2 edges from CPE species were kept and plotted using a spring layout. To identify enriched species, their abundances across all state combinations were systematically compared against the remaining values using a Mann-Whitney U test with the greater-than alternative. Only q-values <0.05 (Benjamini-Hochberg correction) were retained.

### Clustering of species abundance trajectories

Species present at either a median abundance of at least 0.5% within L1, I1, I2, or S1 states, or found in the 24-species guild, were kept to produce a matrix of average species abundance across the four states (n=78). Several K-Means clustering runs with 2 to 14 clusters were performed and evaluated based on their average silhouette scores (scikit-learn v.1.5.2). A local maximum at N=4 (score=0.53, corresponding to C1 to C4 clusters) was observed and kept for further analysis. GTDB accessions associated with MetaPhlAn accessions were retrieved using the MetaPhlAn mapper provided on the official GitHub page (mpa v.Jun23 202403) and GTDB r207, with only 2 SGBs (both of which are unclassified species) missing. All related representative genomes were downloaded and provided to the GToTree pipeline^121^ (v.1.8.16) for tree construction with the −H Bacteria option, leveraging a pre-defined set of 74 single copy gene HMMs and an approximately maximum-likelihood tree construction using FastTree^122^ (v.2.1.11), along with HMMER3^123^ (v.3.4), TrimAl^124^ (v.1.5), Prodigal^125^ (v.2.6.3) and Muscle^126^ (v.5.1).

### Metabolic modelling

Metabolic modelling was carried out with MICOM (v.0.39.0), with the Gurobi solver (v.13.0.2) and taxonomic abundance values previously obtained with MetaPhlAn. Out of the 78 species clustered previously, 65 were found within the “agora201_gtdb207_species_1” database. A Western diet gut medium available in the MICOM default database was used to simulate each community. Two groups of species combinations were modelled separately: (i) all species in the clusters C2, C3, and C4, within samples from S1, (ii) all species in the cluster C4 within samples from S1. For each combination, a tradeoff value was obtained independently with the tradeoff function before being processed with the following MICOM chain of functions: grow, interactions, and summarize_interactions. Global net surplus values for each metabolite were calculated by comparing the results of the consumption_rates and production_rates functions with currency metabolites ignored (proton, water, carbon dioxide, oxygen and hydrogen).

### Enzyme-linked immunosorbent assays and analysis of resulting data

A total of 255 stool samples were aliquoted as 50mg portions into 5mL polypropylene tubes and stored at −80°C until further use. Concentrations of calprotectin, lactoferrin, and myeloperoxidase (MPO) in each stool sample were assessed using commercially available ELISA kits (Eagle Biosciences, USA) according to the manufacturer’s instructions. The three ELISA assays were performed simultaneously for each sample. Absorbance was measured using a Spark® Multimode Microplate Reader (Tecan, Switzerland). Lactoferrin samples were diluted 100× according to the protocol. All sample measurements were performed once, without duplicates, to maximize the number of samples analysed and provide a population overview. Due to the variable number of controls across kits, only 249 samples were processed with all three ELISA assays.

All ELISA results were processed with custom scripts following the manufacturer’s instructions. A linear 1-D function interpolation based on the 450nm absorbance standards values without transformation provided the best results for the two kits with standards and controls (Calprotectin and MPO). Lactoferrin concentration results were multiplied by 100 to account for the dilution factor. Maximum concentrations were defined based on manufacturer’s indications (Calprotectin: 321.12 µg/g, Lactoferrin: 10 µg/mL, MPO: 43.2 µg/g). The highest-concentration calprotectin controls were excluded from the analysis as they span a concentration range higher than population values (>500µg/g) and rely on 600nm absorbance values. Three out of 15 controls failed but with marginal differences (1.3× control half-range on average).

To avoid bias toward any particular state when comparing inflammation markers across CPE status, 121 samples were randomly selected to match the state distribution within the sequencing cohort. Training of a numerical predictor of inflammation marker levels was tested using a Random Forest Regressor with 200 estimators and a similar cross-validation procedure as described before, but without SMOTE over-sampling, which is incompatible with such a model. To simplify the prediction, we later trained a standard Random Forest Classifier using both taxonomic profiles and subject metadata (CPE status, recent past hospitalization, recent antibiotic use, state groups i.e. low-diversity, intermediate, and stable) with a procedure similar to that described before. For each of the 3 tested biomarkers, the third quartile of the distribution among family members was used as a threshold to categorize samples in a binary low vs. high fashion (Calprotectin: 20.9 µg/g, Lactoferrin: 37.3 ng/mL, MPO: 2 µg/g). This leads to a relatively equal split across non-family samples, with proportions over the threshold ranging from 48 to 68% across sample groups and biomarkers.

### Pathway analysis and association with stable states

Functional profiles were generated with HUMAnN3^127^ (v.3.9) with results normalized to sample-level relative abundances with `humann_renorm_table`. Pathway abundance in association with CPE states was computed with independent runs of MaAsLin2^114^ (v.1.18.0) for each pathway level, with a linear model analysis method, TSS normalization and log transformation, subject IDs as a random effect, and gender, age, ethnicity and antibiotic usage as covariates. The resulting set of pathways was complemented with all pathway groups from MetaCyc hierarchies (Nov. 2025, level 1 to 9), each combining one or multiple related pathways. To identify pathway classes enriched in a particular state or combination of states, systematic abundance comparisons across all state combinations were done using Mann-Whitney U tests with a greater-than alternative. The resulting p-values were adjusted for false discovery using the Benjamini-Hochberg correction method and only results with q-value<0.05 were retained. For each pathway class, the (state combination, class ID+level) pair with the highest Mann-Whitney U statistic was selected to guide analysis (**Supplementary Table 4**), with the main results highlighting manually selected classes. Associations between pathways and species were defined based on systematic Spearman correlation calculations between species abundances and targeted pathway abundance values, with Benjamini-Hochberg correction on p-values (threshold of 0.05). Ridge regression models for stable state predictions were generated using the scikit-learn (v.1.5.2) LogisticRegression implementation with L2 penalty, the ‘lbfgs’ default solver and a maximum of 5000 iterations. Categorical variables were one-hot encoded and numerical variables were normalized with scikit-learn’s standard scaler. Brier scores were calculated with scikit-learn’s ‘brier_score_loss’ method.

### Metagenomic assembly and protein searches

Metagenomic assemblies were constructed with MEGAHIT^128^ (v.1.2.9) with default options. Reads were mapped back to their respective assemblies with minimap2^129^ (v.2.28-r1209) for coverage analysis, and further used for binning with MetaBAT2^130^ (v.2.18.23). A set of 49 Enzyme Commission (EC) numbers covering butyrate and polyamine metabolism was manually selected and further mapped against the KEGG database to obtain related KO identifiers and HMM profiles from the KOfam database^131^ (release 2019/4/9). Gene finding on the metagenomic assemblies was done with Prodigal^125^ (v.2.6.3) and the resulting proteins were systematically compared against the HMM profiles. Contig taxonomy was obtained by searching for ANI similarity either at the contig or at the bin level with skani^132^ (v.0.3.1) against the GTDB reference database (release r232) with a species-level threshold of 95% ANI and a preference for bin-level annotations where available. For a subset of ECs with poor coverage, related proteins were manually retrieved from UniProt and used to produce custom HMM profiles with hmmbuild (**Supplementary Table 8)**. For each custom profile, input proteins were scored against their respective profile and the minimum value was used as a threshold.

### Analysis of additional global cohorts

Metagenomic datasets were downloaded from the ENA database and processed in a similar fashion as the CPE cohorts (same software and database versions), including fastp quality filtering, HoCoRT based human read removal and MetaPhlAn based taxonomic classification. 11 samples were not retrievable from the database or had insufficient depth and were therefore excluded from the final dataset. Generalized UniFrac distances^133^ were calculated using the ‘generalized’ function from the python unifrac library (v.1.5.1), leveraging a publicly available tree associated with the CHOCOPhlAn SGB database (http://cmprod1.cibio.unitn.it/biobakery4/metaphlan_databases/). Samples were assigned state-group with the label propagation method implemented in scikit-learn (LabelPropagation, v.1.5.2) with a radial basis function kernel. The stability of results was tested with a Monte Carlo approach with 100 re-runs of label propagation on random subsamples (80%) of the un-labelled pool, leading to an average label concordance of 99.41%. 64 samples (<1.6% of total assignments) with a top-two posterior margin below 0.5 (i.e., the assigned cluster had less than 75% relative dominance over the next-best cluster) were furthermore flagged as unstable in the output table. Group convex hull centroids were calculated as the average values of the convex hull points obtained with the ConvexHull SciPy function. To derive a one-dimensional gradient score, each sample was projected onto the axis defined by the vector connecting the “Low-diversity” and “Stable” state-group centroids in PCoA space, with signed scalar distances computed via dot product against the unit direction vector.

