## Supplementary notes for "Successive and transient states with unique microbial and host signatures underlie CPE decolonization and global gut microbiome recovery"

### Supplementary Note 1: Construction of the microbiome recovery network

While the dynamics behind gut microbiome recovery remain to be fully characterized, we hypothesized here that microbial recovery, when individuals are not subject to important external contributions such as probiotics, involves gradual abundance shifts with a sequential engraftment of new species rather than large abundance jumps. To that end, we aimed to identify an ideal number of clusters that would provide the best representation of the different taxonomic configurations along the dynamics present in our dataset by sequentially increasing the number of flat clusters from an initial hierarchical agglomerative clustering based on Bray-Curtis distances, which were further evaluated using mean silhouette score (**Supplementary Fig. 24A**). Results showed a local, albeit faint, stability index inflection at 9 clusters, with a higher mean silhouette score and relatively good separation when plotted along the two main PCoA axes (**Supplementary Fig. 24B**), with clear internal substructures (**Supplementary Fig. 24C**). Given the nature of this clustering, we decided to refer to our clusters as “states” to emphasize that the states described here reflect the predominant composition at different time points during the recovery in our cohort, but can harbor substantial intra-state variability and, especially for the intermediate states, no clean distinction across linked states but rather a continuum.

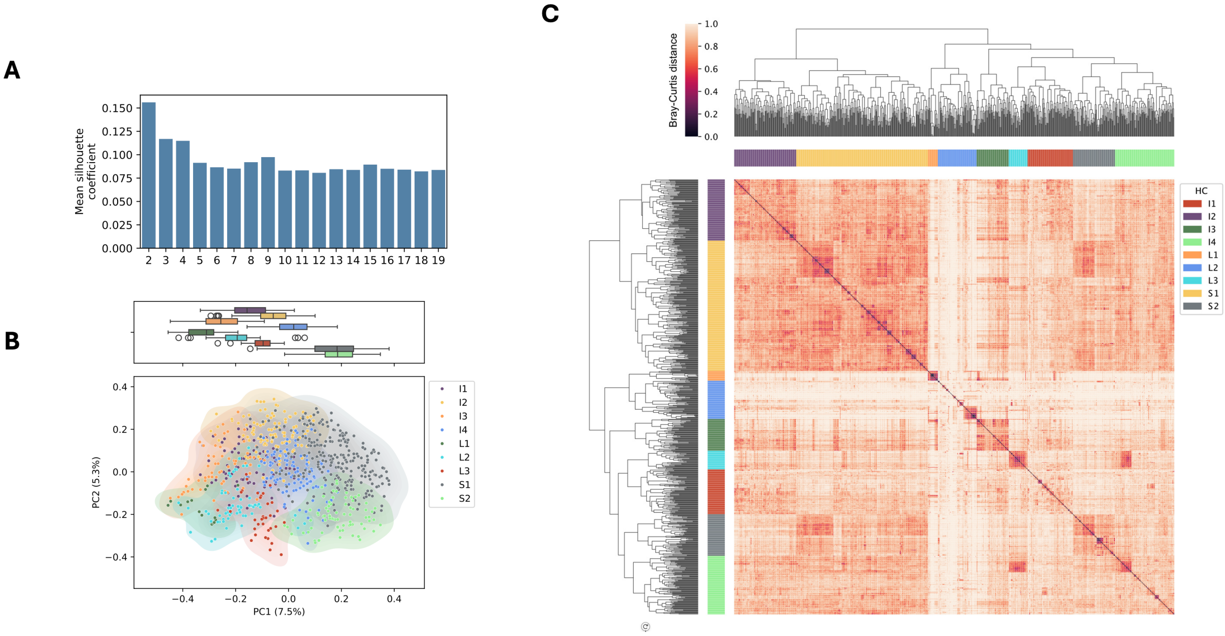


**Supplementary Fig. 24**: **State-level clustering based on samples' Bray-Curtis distances.** (**A**) Mean silhouette coefficients obtained by segmenting the same hierarchical clustering with a variable number of cluster counts. (**B**) Bray-Curtis PCoA with each state (cluster) represented in a different color using 9-cluster segmentation. (**C**) Cluster map representing Bray-Curtis distances across samples with the corresponding state assignment.

#### Supplementary Note 2: Pathway associations across microbial states

Microbial states are expected to differ not only in composition but in the metabolic functions they support, which may underlie their contrasting associations with gut health and pathogen colonization. Unique pathways enriched in low diversity and early intermediate states mostly reflect their corresponding taxonomic composition (**Supplementary Fig. 25A**). As such, the fungi-rich L2 cluster shows high pathway abundance for related ceramides and ergosterol biosynthesis, linked to intestinal epithelial barrier integrity[1] and to yeast cell wall biosynthesis[2], respectively. States harboring *K. pneumoniae* and *E. coli* (L1 and I3, respectively) display a higher abundance of menaquinone (vitamin $K_2$) biosynthesis, an important electron carrier for anaerobic respiration in low-oxygen environments[3–5], along with D-glucarate and D-galactarate degradation and heme acquisition used by *K. pneumoniae* as a sole source of carbon[6] and iron[7] respectively, favoring its growth during infection.

While short-chain fatty acids (SCFA) are globally associated with beneficial effects, their production in the gut microbiome relies on a wide array of bacteria and conditions, with some SCFA pathways being predominantly found in low-diversity configurations. Interestingly, stratification between microbial states allowed for a clear distinction across SCFA pathways. As such, lactate biosynthesis pathways were found enriched in low-diversity states (**Figure 4A**), supporting its association with gut microbiome dysbiosis and *K. pneumoniae* growth, with prior reports linking increased *K. pneumoniae* virulence with high lactate concentrations[8,9]. Stable states show an enrichment for L-alanine fermentation via the Stickland reaction, a precursor of both butanoate and propanoate and associated with some *Clostridium* species[10] (**Supplementary Fig. 25B**). On the other hand, (*S*)-propane-1,2-diol degradation pathway shows substantial increased abundance in *K. pneumoniae*-rich L1 state, suggesting an important contribution of this pathway in *K. pneumoniae* propanoate production, in line with previous findings[11]. Similarly, acetate production pathways diverge between states and is linked to the “bifid shunt” pathway[12] for *B. longum* rich L3, but is defined by acetylene anaerobic degradation and hexitol fermentation for *E. coli* and *K. pneumoniae* rich states. Interestingly, systematic comparison of pathways linked to pyruvate fermentation, a major precursor of SCFAs, highlighted a higher abundance of both a major pyruvate to butanoate pathway and the *Clostridium acetobutylicum* acidogenic fermentation process, highlighting the potential importance of some *Clostridium* species for SCFA production.

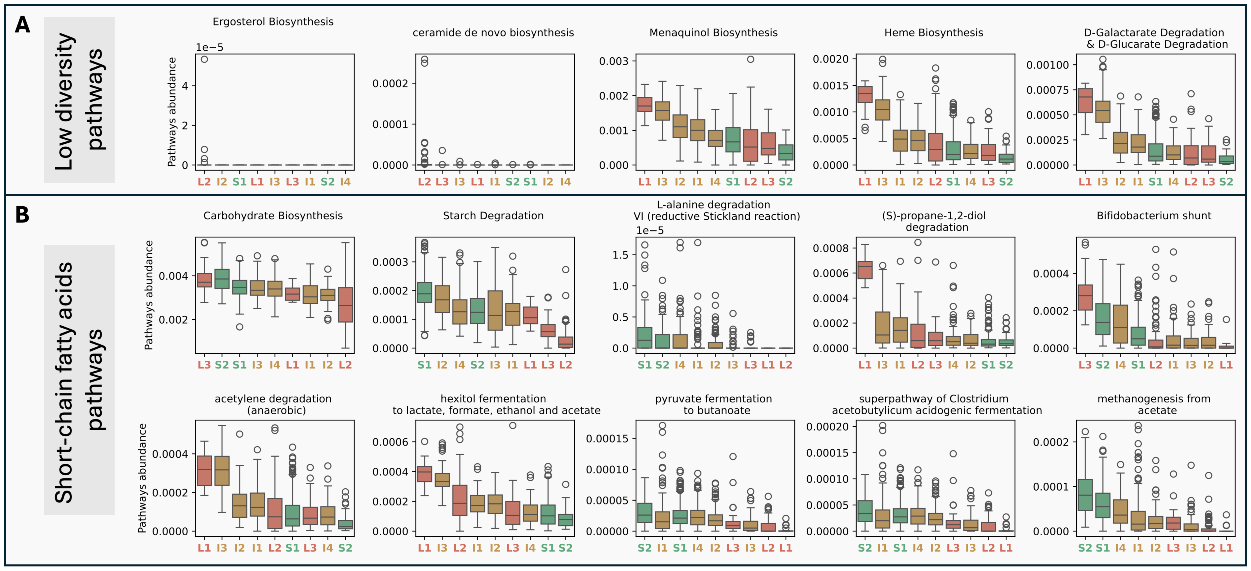



**Supplementary Fig. 25**: **(A) Low diversity states show unique metabolic signatures linked to their species composition. (B) Short-chain fatty acids production displays variable pattern across states.** HUMAnN3 pathways distribution across states. States' orders are based on state-average pathway abundance. Plots represent pathways group at various level, each encompassing one or more pathways, described in **Supplementary Table 5.**

### Supplementary Note 3: Machine learning models to predict the inflammation marker levels and stability

Models trained on subject metadata predicted elevated levels of all three gut inflammation biomarkers with moderate performance (median AUC > 0.75), which improved further with the addition of taxonomic abundance (median AUC > 0.8; **Supplementary Fig. 26A**). In particular, while taxonomic information demonstrated the highest importance (60%), age also played a role (16%) in the performance of these models, consistent with an “inflammaging” pattern[13] (**Supplementary Fig. 26B**). Several of the species found to be positively associated with inflammation markers in our models also support the hypothesis that they may serve as inflammation triggers, especially *Clostridium symbiosum* and *E. faecalis* (**Supplementary Fig. 26C**). These results suggest that host factors are directly linked to gut microbiome stability, which further enables CPE decolonization. In line with those results, we tested the strength of taxonomic, demographic and clinical factors to predict the transition from non-stable to stable states (**Supplementary Fig. 27**). Increasing the number of covariates improves calibration before reaching a plateau with a Brier score of 0.1 (21% improvement), indicating that access to stable states likely depends on additional extrinsic factors (e.g. host genetics, diet, or medication), consistent with the complex etiology of inflammation.

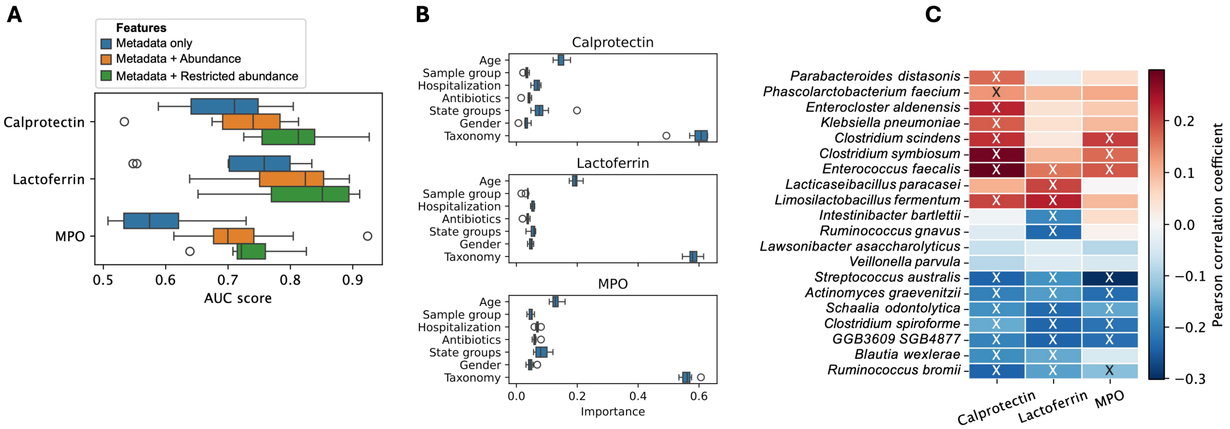


**Supplementary Fig. 26**: **Microbiome and patient metadata features enable prediction of gut inflammation levels.** (A) AUC-ROC values for prediction of high levels of 3 gut inflammation biomarkers. Restricted abundance limits the taxonomic features to the union of the top 10 most important features observed in at least 5 folds (N=10) in the previous predictions with all species (Metadata + Abundance). (B) Summed importance of features within each category (normalized to 1) across train-test folds (N=10). (C) Pearson correlation coefficients for microbial features used with levels for inflammation markers. Cross annotations denote p-value $\leq 0.05$.

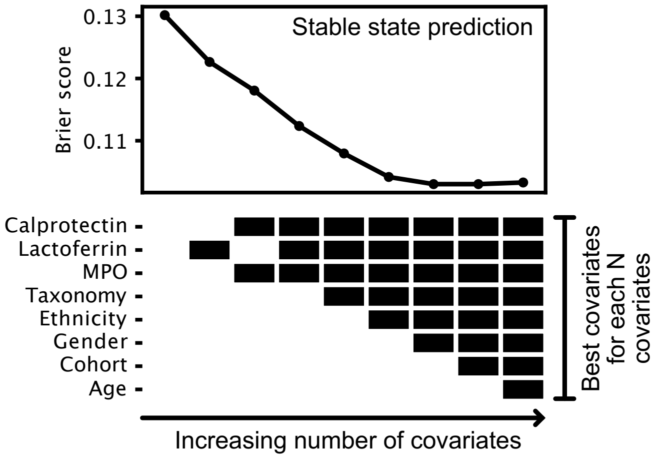


**Supplementary Fig. 27**: **Stable state prediction demonstrates moderate accuracy over random and the high importance of host features.** (Top) Brier scores representing the calibration accuracy of probability estimates from a ridge logistic regression model predicting the probability that the next paired sample will be in a stable state. (Bottom) Combination of covariates yielding the best performance for each given number of covariates, evaluated across all possible combinations. Of note, baseline prediction accuracy without any information (random) is 0.13 (left column).

### Supplementary Note 4: Human gut microbiomes harbor several low-diversity sub-states

While all low-diversity samples share a common single-species high-abundance signature (**Supplementary Fig. 28A**), many external low-diversity assignments were found in the upper-left region of the projection, close to the stable samples (**Figure 5G**). This seemingly close distance is linked to the presence of many extremely high-abundant *Segatella copri* (previously *Prevotella copri*) samples, impacting multiple external cohorts (**Supplementary Fig. 28B**). Those samples share a common aging signature with other low-diversity and intermediate states (**Supplementary Fig. 28C**), supporting their inclusion in the low-diversity group. Nonetheless, *S. copri* was previously found to have ambivalent associations with opposite health conditions[14], which could be explained by its unique position in our dataset, with a close proximity to stable communities. Additionally, our global dataset displayed many additional low-diversity sub-configurations in the gut microbiome (**Supplementary Fig. 29**), following the Anna Karenina principle[15], in which low-diversity microbiomes are more likely to harbor unique communities. Those results highlight the heterogeneity within low-diversity states, which must be considered when linked to host phenotypes.

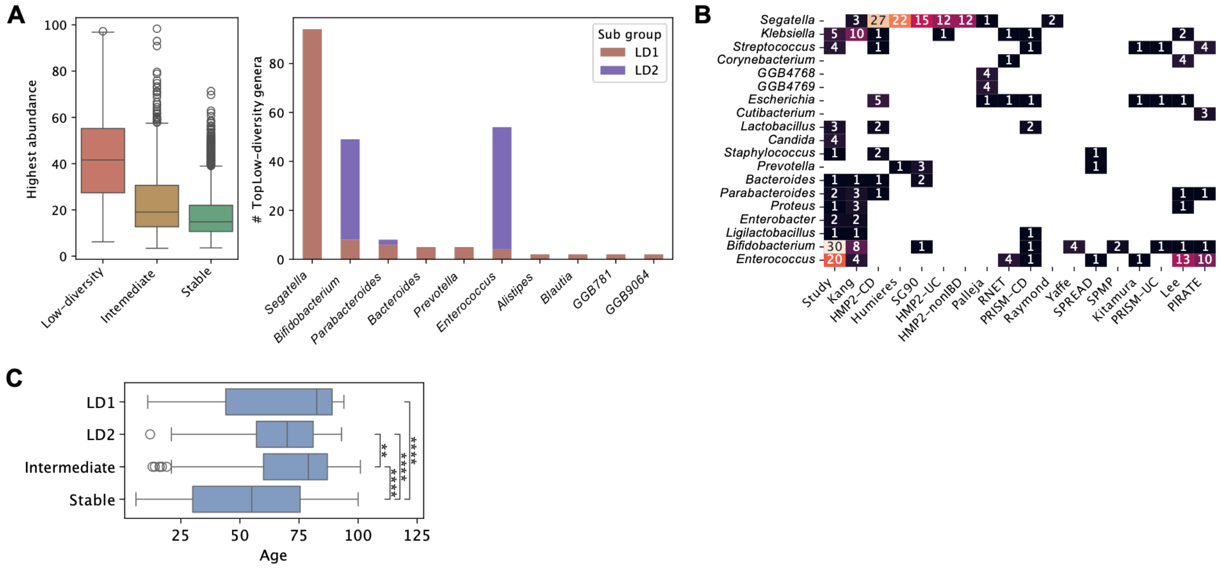


**Supplementary Fig. 28**: **Low-diversity samples encompassed variable high-abundant single-species configurations**. Low-diversity samples were split into two groups based on their PC2 distance (**Figure 5G**): LD1 (PC2 $\geq$ -0.2) and LD2 (PC2 $<$ -0.2). (A) [left] Abundance distribution of the most abundant species within each sample for each group, [right] Number of species for the top 10 most prevalent genera when considering the more abundant species found in the low-diversity group. (B) Corresponding count distribution of each genus across cohorts. (C) Age distribution across groups. Mann Whitney U-tests (two-sided, ** = p-value $\leq 0.01$, **** = p-value $\leq 0.0001$)

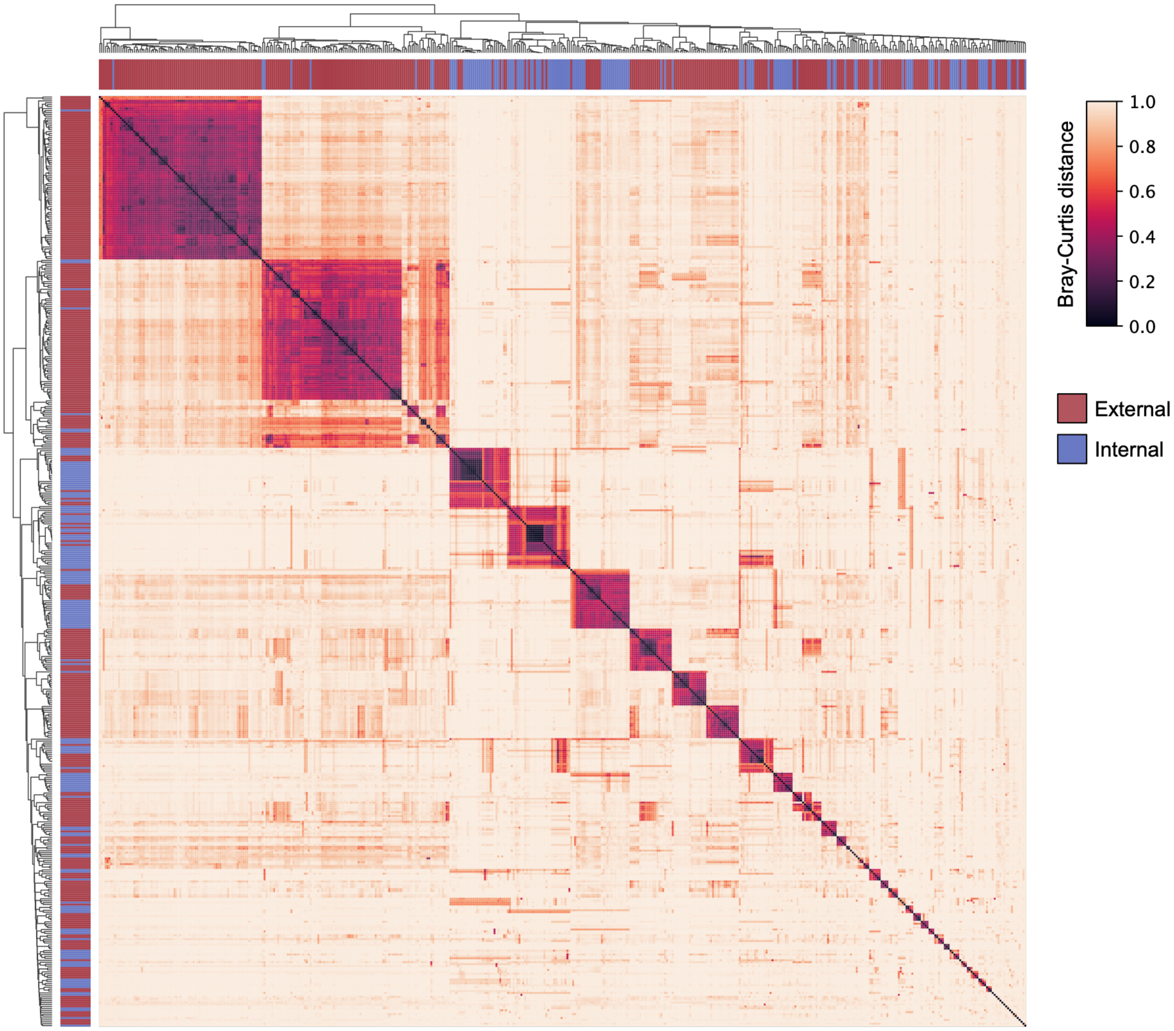


**Supplementary Fig. 29**: **External cohorts reveal additional substructure within low-diversity configurations.** Bray-Curtis distance matrix for all samples within the 10% quantile range of Simpson diversity (extremely low-diverse samples, N=484) with hierarchical clustering

### Supplementary Note 5: Intra-species diversity in *Blautia* and *K. pneumoniae*

#### 1. *Blautia species diversity and B. producta uniqueness*

Our results indicate that several *Blautia* species seem to play an essential role in the establishment of a stable microbiome and decolonization of *K. pneumoniae*. However, one species, *B. producta*, forms a unique microbial hub with *C. innocuum*, *Erysipelatoclostridium ramosum*, and *Enterocloster bolteae* (**Figure 3B, species group A**), the last two being formerly part of the *Clostridium* genus, found in group A and associated with adverse conditions[16,17]. Moreover, our co-abundance network suggests that this small hub is globally excluded by the 24-species guild, similarly to *K. pneumoniae*. Additionally, *B. producta* was the only species negatively associated with fast decolonization when compared to regular decolonization with differential abundance analyses, while both *E. coli and K. pneumoniae* were not associated (**Supplementary Fig. 30**). These results align with previous observations in this study, with *B. producta* being the only *Blautia* enriched within $CPE^+$ samples (**Figure 1C, left**), suggesting that this species is associated with a reduced ability to decolonize CPE.

Intriguingly, *B. producta* has been linked to many beneficial outcomes in several studies, notably for the strong ability of some strains to inhibit vancomycin-resistant *Enterococcus* in combination with *E. bolteae,* but without reported inhibition of Gram-negative bacteria[18,19]. Another recent study associated *B. producta* with direct anti-inflammatory effects on its host via modification of host-secreted long-chain fatty acids[20]. We therefore wondered whether those differences could be explained by species or strain variation. Recent genome-based clustering has reassigned *B. producta* genomes to different *Blautia* species (GTDB r226), suggesting significant genomic divergences within the genus. Following this observation, we compared our genomes with external *B. producta* genomes and found that all our *B. producta* strains were associated with *Blautia coccoides*, a former species of the *Clostridium* genus*,* which was reclassified as a *Blautia* species with several *Ruminococcus* species[21]. Analysis of our *B. coccoides* strains did not reveal any association with *C. innocuum* or state-strain specificity, despite some lineage structure (**Supplementary Fig. 31A,B**), but a clear enrichment during intermediate states (**Supplementary Fig. 31C**). Intriguingly, recent work suggested that *B. coccoides* should be considered a heterotypic synonym of *B. producta* based on 16S and WGS similarities[22]. Our results, however, indicate that the *B. producta* phylogeny likely encompasses unrelated strains with substantial phenotypic differences, suggesting that a careful *B. producta* classification should be strongly considered in future work to provide an accurate understanding of the contribution of beneficial members of this species to the gut microbiome.

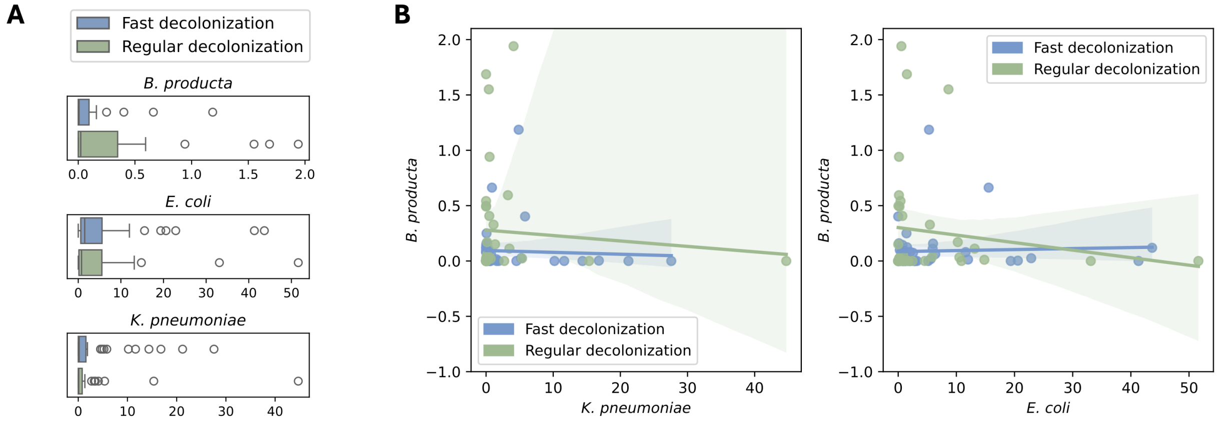



**Supplementary Fig. 30**: ***Blautia producta* is associated with regular decolonization when compared to subjects with fast decolonization.** (**A**) Species abundance distribution of *B. producta* and the two main CPE carriers *Escherichia coli* and *Klebsiella pneumoniae* in samples from subjects going through regular or fast decolonization. (**B**) Scatterplots comparing *B. producta* abundance against the two other species. Overlays represent a linear regression model fit with a 95% confidence interval.

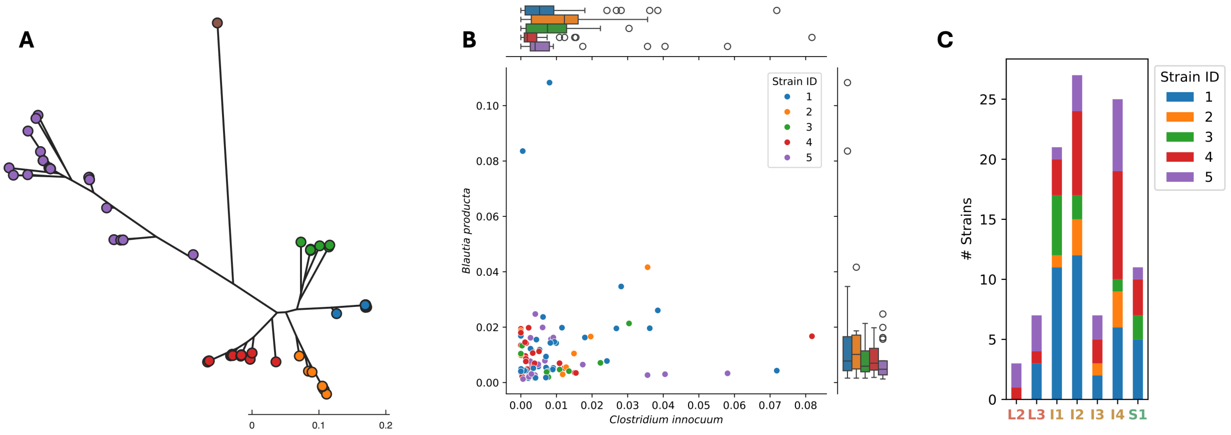



**Supplementary Fig. 31**: ***B. producta* (*B. coccoides*) strains display delineated structure but similar states and association patterns.** (**A**) Phylogenetic representation of *B. producta* isolates based on StrainPhlAn output phylogeny. (**B**) Scatterplot and boxplots representing *B. producta* and *Clostridium innocuum* species abundance distribution, colored based on *B. producta* strain

IDs. (**C**) Number of *B. producta* strains found within each state. Strain IDs color in (**B**) and (**C**) match strain nodes in (**A**).

2. *Strain profiling indicates K. pneumoniae strain-level variability during recovery*

Combining results from a generalized strain deconvolution method with strain-typed isolates (**Methods**), we identified 15 *K. pneumoniae* strain clusters in our dataset, among which 5 can be associated with known *K. pneumoniae* strain types (**Supplementary Fig. 32**). Two strain clusters (SC6 and SC7) appear to be prevalent only during intermediate and stable states, which can be linked to ST14 and ST218, respectively, two strain types associated with high antibiotic resistance and virulence[23,24]. On the contrary, the strain cluster SC2 related to the high-risk strain type ST307[25] is predominantly enriched in intermediate states but was not found in stable states, suggesting potential inhibition-specificity of stable communities against unique strain types.

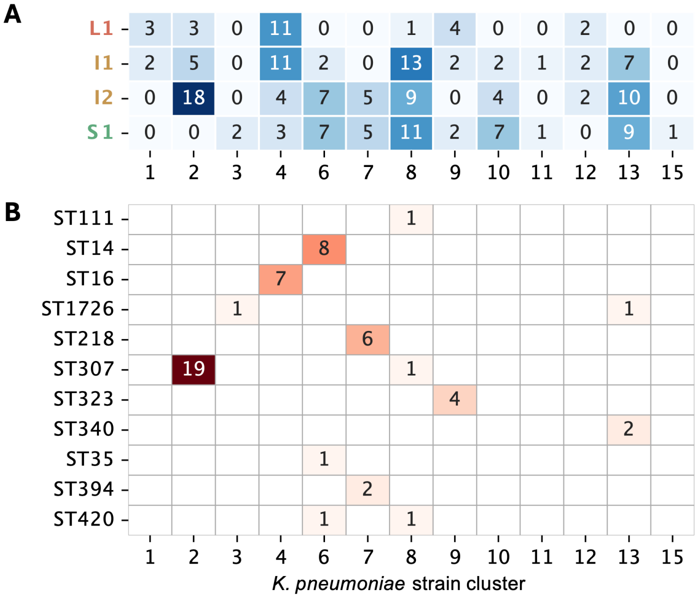


**Supplementary Fig. 32**: ***K. pneumoniae* strain types display variable prevalence across recovery stages.** (A) Number of strains for each state based on StrainPhlAn clustering. (B) Number of *K. pneumoniae* strain types associated with each StrainPhlAn cluster, based on isolate assembly data. Cluster 5 and 14 were excluded as not containing a single sample in both subsets.

#### Methods

Strain-level profiling was performed for all available species using StrainPhlAn embedded in the MetaPhlAn package (v.4.1.1), with PhyloPhlAn’s accurate mode enabled. Strains were further clustered into strain groups using a fast hierarchical Bayesian clustering provided by fastbaps[26] (v.1.0.8) with default prior optimization and 100 bootstraps. Enrichment of a strain group within strains sharing a given attribute (e.g., host phenotype or strain type) was defined using a p-value obtained from hypergeometric distribution survival function results (similar to a one-tailed Fisher’s exact test) with Benjamini-Yekutieli correction. For the *Blautia producta* comparison against GTDB, all accessions corresponding to the *Blautia producta* NCBI taxonomy in GTDB r226 were retrieved from NCBI and used as reference genomes alongside metagenomic sample profiles in a new StrainPhlAn run. For *Klebsiella pneumoniae*, reads from isolates of this species reported in our previous study[27] were first mixed with metagenomic samples during the StrainPhlAn and strain clustering procedures. Separately, isolate reads were assembled using the Shovill assembly pipeline (v.1.1.0) with an estimated genome size of 6Mbp, leveraging the SPAdes genome assembler[28] (v.4.2.0), and further characterized with Kleborate[29] (v.3.2.4) with default arguments.

**Supplementary Note 6:** AMR gene composition is highly variable across microbiome recovery states

While short-read sequencing does not provide efficient species-level associations for antimicrobial resistance (AMR), recent metagenomic (MGX) screening tools based on k-mer profiling aim to provide a comprehensive view of the global AMR landscape within cohorts[30]. Leveraging our well-characterized cohort for carbapenem resistance, we first compared our PCR results against the MGX metagenomic carbapenem associations within our samples and found substantial differences when all antibiotic resistance ontologies (AROs) from MGX were considered (**Supplementary Fig. 33A, left**). However, limiting our analysis to AROs targeted by PCR in our protocol (**see methods**) eliminated samples associated solely with carbapenems via MGX profiling (**Supplementary Fig. 33A, middle**). Since genes associated with antibiotic resistance can play versatile and non-essential roles, such as efflux pumps, we next restricted our analysis to MGX ARO associations with direct mechanisms to AMR, substantially reducing metagenomic-only associations, with PCR result profiling overlapping more than 90% of the combined associations (**Supplementary Fig. 33A, right**). As observed, a large proportion of PCR associations were not found with MGX, even when all AROs were considered, which most likely results from the low abundance and resulting low coverage of the carrying species (**Supplementary Fig. 33B,C**, 4% and 1.8% abundance in PCR-only samples for *E. coli* and *K. pneumoniae* respectively), highlighting the relatively low sensitivity of some of these methods for obtaining a comprehensive view of AMR profiles in samples without high abundance of associated carriers, as observed in intermediate states.

We further explored whether other AMRs follow similar patterns to carbapenem resistance across recovery states or show different trajectories. Grouping all available AROs with direct mechanisms to drug class based on AMR database (CARD) information, we observed a steady decrease in the number of drug classes carried within samples across recovery states (**Supplementary Fig. 34A,B**), with *K. pneumoniae*-rich L1 and *E. coli*-rich I3 states displaying the highest number of drug classes, quickly followed by the *Enterococcus*-rich L2 state. Interestingly, samples from the S2 state display the lowest average number of drug classes within its group (2.8), substantially lower than the other stable state S1 (5, Mann-Whitney U test p-value $< 0.002$), suggesting that some stable configurations might be more efficient than others in reducing global AMR reservoirs. Several AMRs display a strong decline in prevalence during the transition phase based on MGX results, which could be overestimated as observed with carbapenem results. On the other hand, some AMRs can be found across most states, except the stable ones (**Supplementary Fig. 34A**), with AMRs from the same class displaying similar patterns, such as those in the MLS (Macrolide, Lincosamide, and Streptogramin) group. Systematic comparison of sample drug class counts with species prevalence highlighted *E. faecium, E. gallinarum*, and *K. pneumoniae* as the only three species with significant enrichment in those samples (p-value $\leq 0.05$, **Supplementary Fig. 34C**), supporting the importance of those species in global AMR carriage in the human gut. While additional work would be required to confirm those observations, our analysis provides a global view of the AMR landscape across recovery stages, with noticeable differences in AMR dynamics across drug classes, suggesting that a one-size-fits-all strategy may be insufficient to achieve broad AMR reduction.

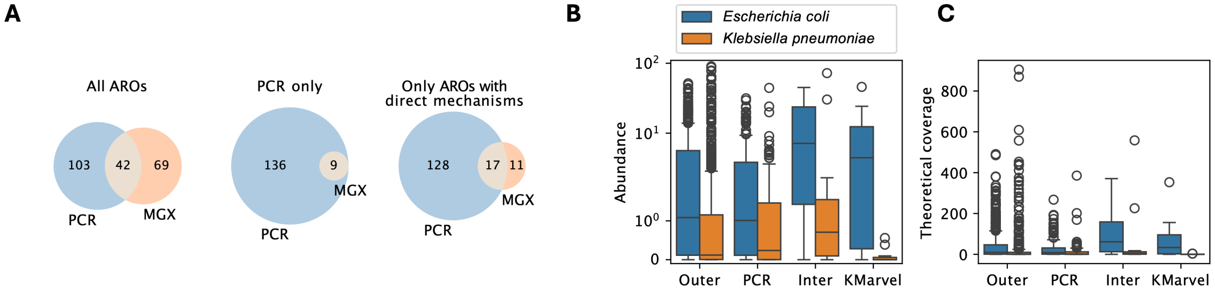


**Supplementary Fig. 33**: **KMarvel prediction assessment.** (**A**) Venn diagrams representing the sample overlap between PCR and metagenomics (MGX) kmer-based carbapenem profiling, considering all antibiotic resistance ontologies (ARO) (left), genes targeted with our PCR analysis (middle), or a constrained list of ARO with direct mechanism (right). (**B, C**) *E. coli* and *K. pneumoniae* abundance can be linked with the misidentification of kmer-based AMR identification tool. Species abundance distribution and theoretical coverage across overlap groups between PCR and KMarvel results.

Theoretical coverage was calculated for each sample individually based on the following formula, assuming an average 5Mb genome size: $Total\ bacterial\ reads\ \times Species\ abundance\ /\ 5,000,000$

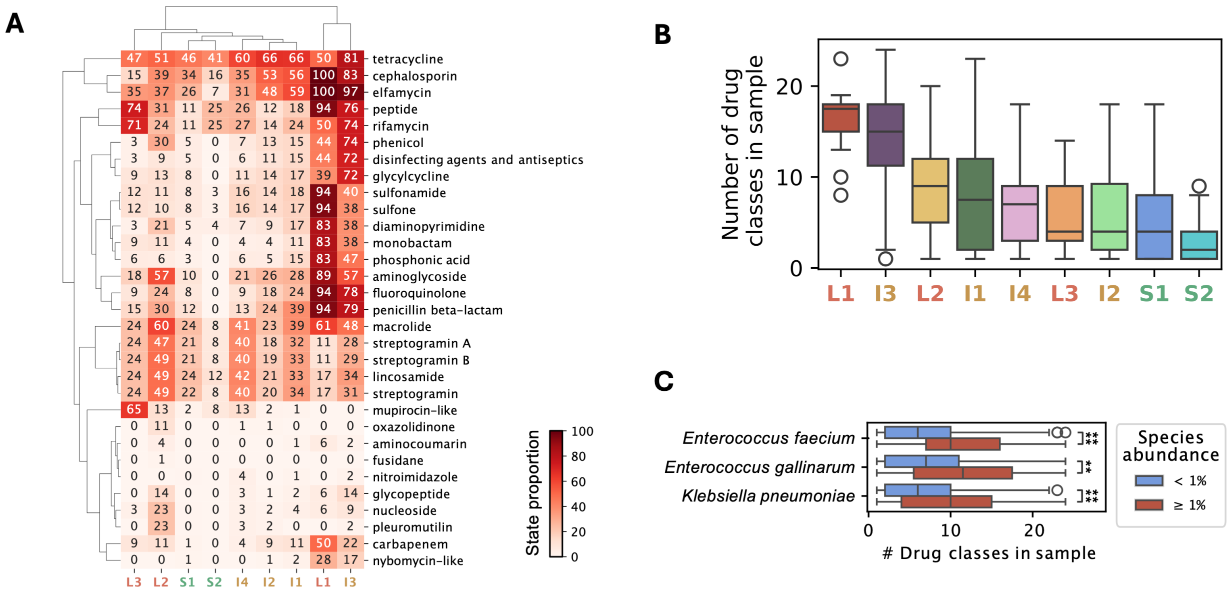


**Supplementary Fig. 34**: **Recovery is associated with a global decrease in AMR proportion across drug classes.** (**A**) Heatmap representing drug class prevalence across microbial states. (**B**) Drug class distribution across states. Only AMRs with a direct mechanism were considered here. (**C**) Distribution of drug classes across samples split by species abundance (1% threshold). ∗∗ and ∗∗∗∗ denote p−value<0.01 and <0.0001, respectively.

#### Methods

Metagenomic antimicrobial resistance profiling was performed with K-MARVEL[30] (v.1.0.0) leveraging the Comprehensive Antibiotic Resistance Database[31] (CARD, v.4.0.1) and parameters --min-length 100 --kmer-size 6 --extension-size 9. Antibiotic Resistance Ontology (ARO) results were further pruned to retain only AROs with direct mechanisms: only those containing "antibiotic inactivation", "antibiotic target alteration", "antibiotic target replacement", or "antibiotic target protection" in their CARD resistance mechanism descriptions were retained. For initial carbapenemase gene analysis, two additional AROs, PBP3 and soxS, were removed from the direct mechanisms comparison as they mostly depend on indirect mechanisms despite containing direct mechanism terms[32,33].
