## Supplementary figures for "Successive and transient states with unique microbial and host signatures underlie CPE decolonization and global gut microbiome recovery"

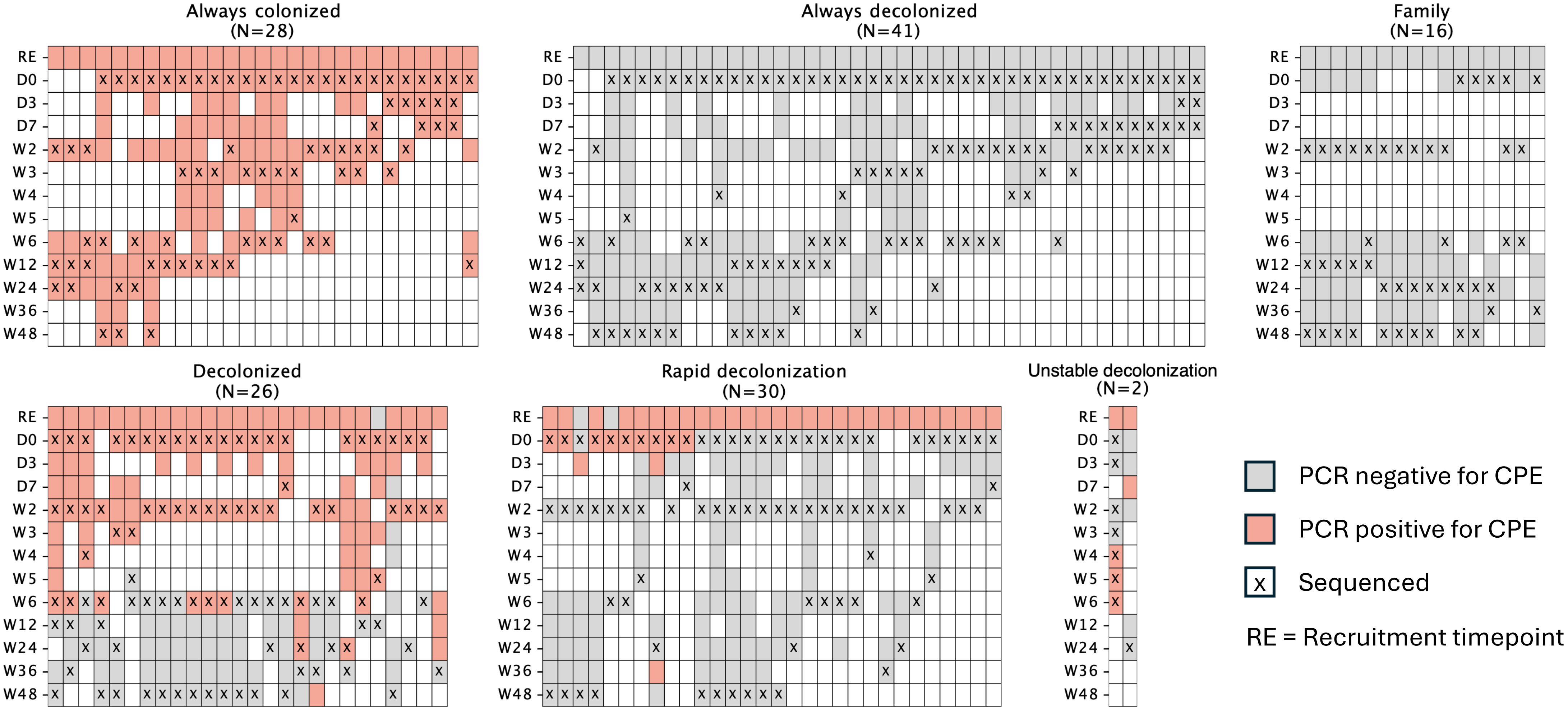


**Supplementary Figure 1**: **Subject groups as a function of their CPE colonization status and trajectory**. Subjects were classified based on CPE status across timepoints. A subset of stool samples covering each individual’s time course was selected for metagenomic sequencing (X).

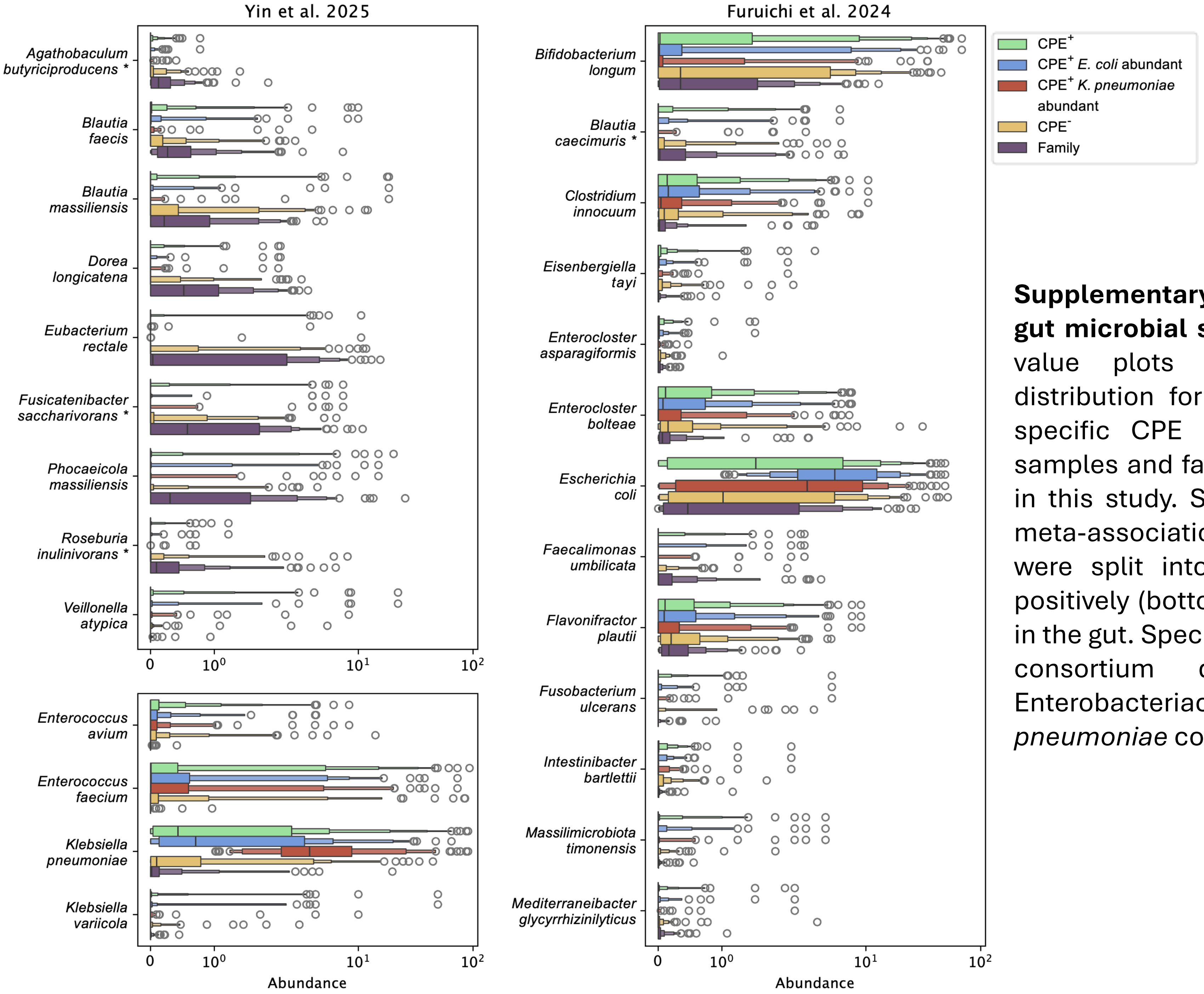


**Supplementary Figure 2**: **Relative abundance patterns for gut microbial species identified in other studies**. Letter-value plots representing $\log_{10}$ relative abundance distribution for $CPE^+$ samples, $CPE^+$ samples carrying a specific CPE species (≥1% relative abundance), $CPE^-$ samples and family members based on metagenomic data in this study. Stars (*) indicate species also found in our meta-association analysis. Species identified in Yin et al. were split into two parts i.e. negatively (top left) and positively (bottom left) associated with Enterobacteriaceae in the gut. Species from Furuichi et al. are based on the A-18 consortium described in their publication for Enterobacteriaceae control but primarily targeting *K. pneumoniae* colonization.

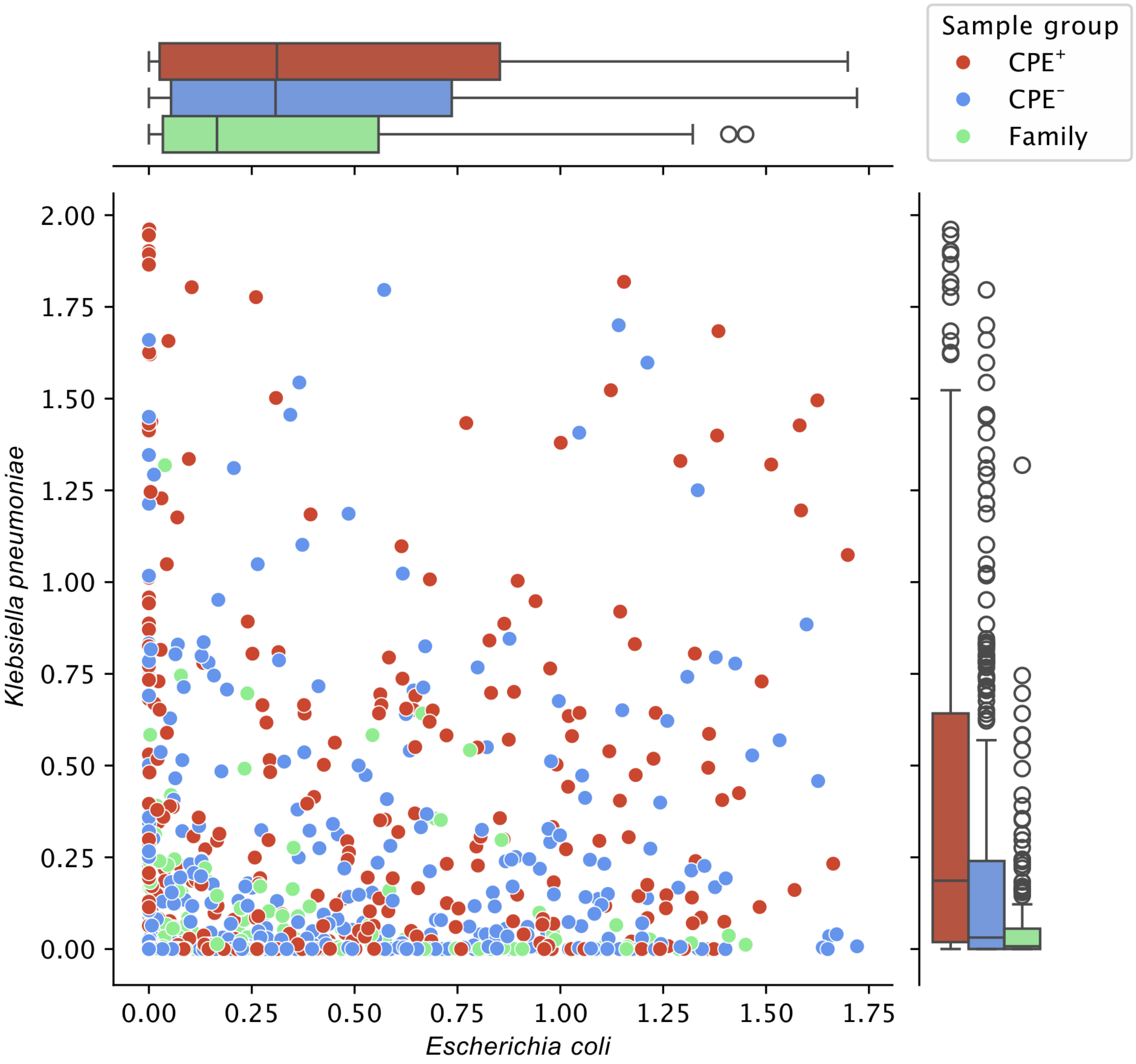


**Spearman correlations**

| Group | ρ | p-value |
| --- | --- | --- |
| $CPE^+$ | 0.09 | 0.12 |
| $CPE^-$ | 0.18 | 0.0004 |
| Family | -0.06 | 0.4 |

**Supplementary Figure 3**: ***Klebsiella pneumoniae* and *Escherichia* coli abundances are weakly correlated in the gut microbiome**. Scatterplot and boxplots displaying the $\log_{10}$ abundance distribution for *K. pneumoniae* and *E. coli* across sample groups. The right table displays Spearman correlation coefficients (ρ) and the associated p-value for each group.

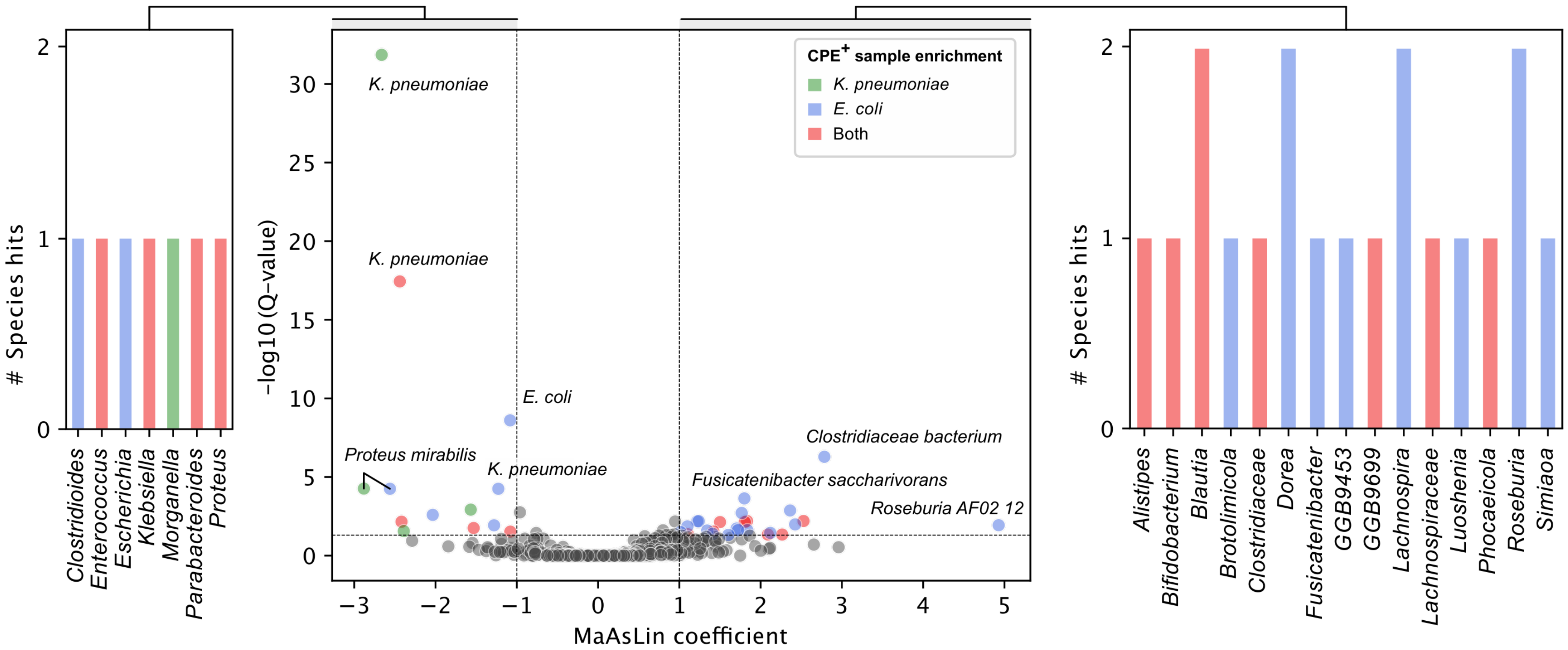


**Supplementary Figure 4**: **Species-level association analysis reveals both shared and pathogen-specific enrichments**. Differential abundance analysis, with either $CPE^+$ *E. coli* and *K. pneumoniae* carrying samples, or both (≥1% relative abundance) vs. all $CPE^-$ samples. X-axis represents the association coefficients and y-axis the –log 10 q-values. Dotted lines represent fixed thresholds at 0.05 (q-value) and -1/1 (coefficient). The number of species passing these thresholds was summed by genus and represented in the adjacent barplots.

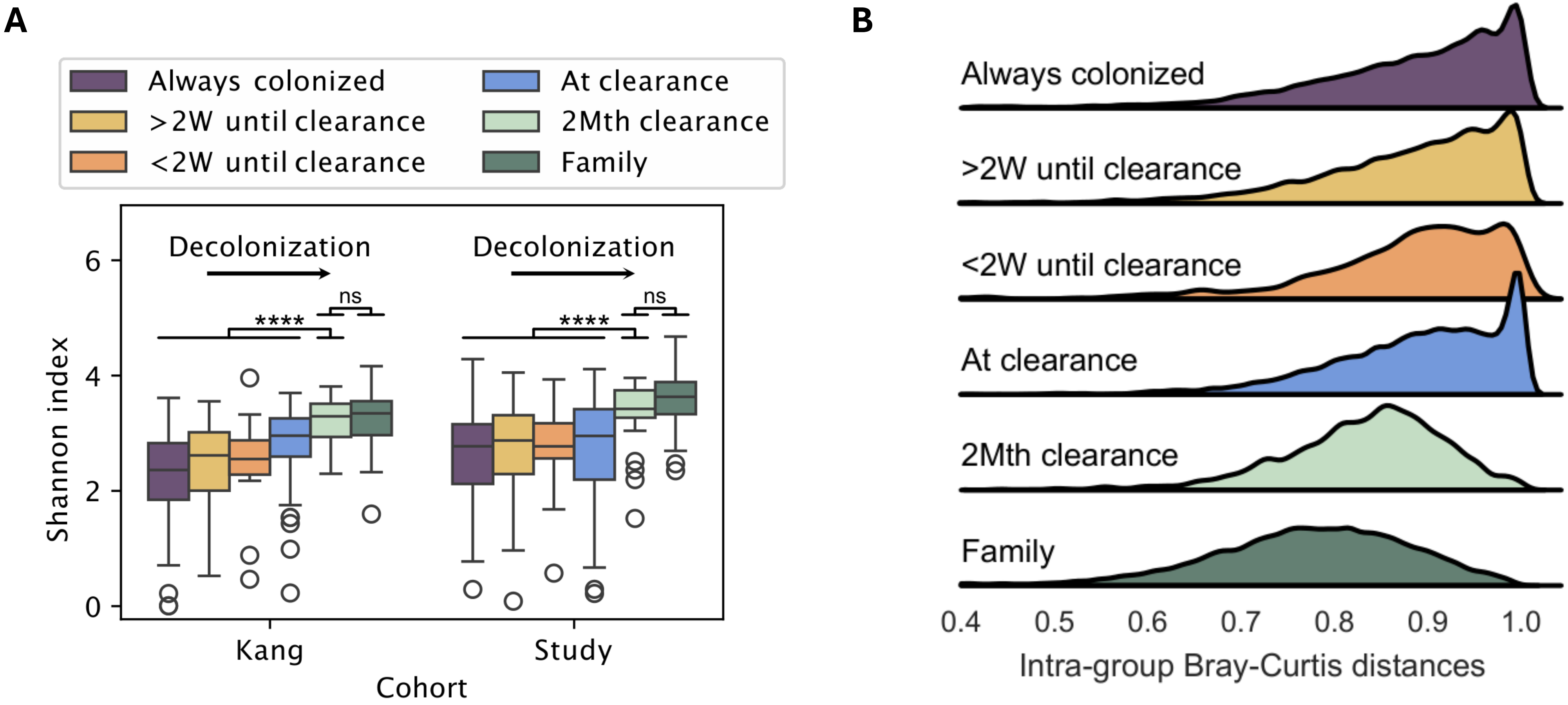


**Supplementary Figure 5**: **Subjects exhibit alpha diversity gain before CPE clearance but retain high inter-group microbiome variation.** (A) Microbiome alpha diversity (Shannon index) in relation to time of CPE clearance in the two longitudinal cohorts analysed here. P-values are based on two-sided Mann-Whitney U-tests (**** = p-value $\leq 0.0001$, ns = non-significant). (B) Distribution of intra-group Bray-Curtis dissimilarity values as a function of time to CPE clearance.

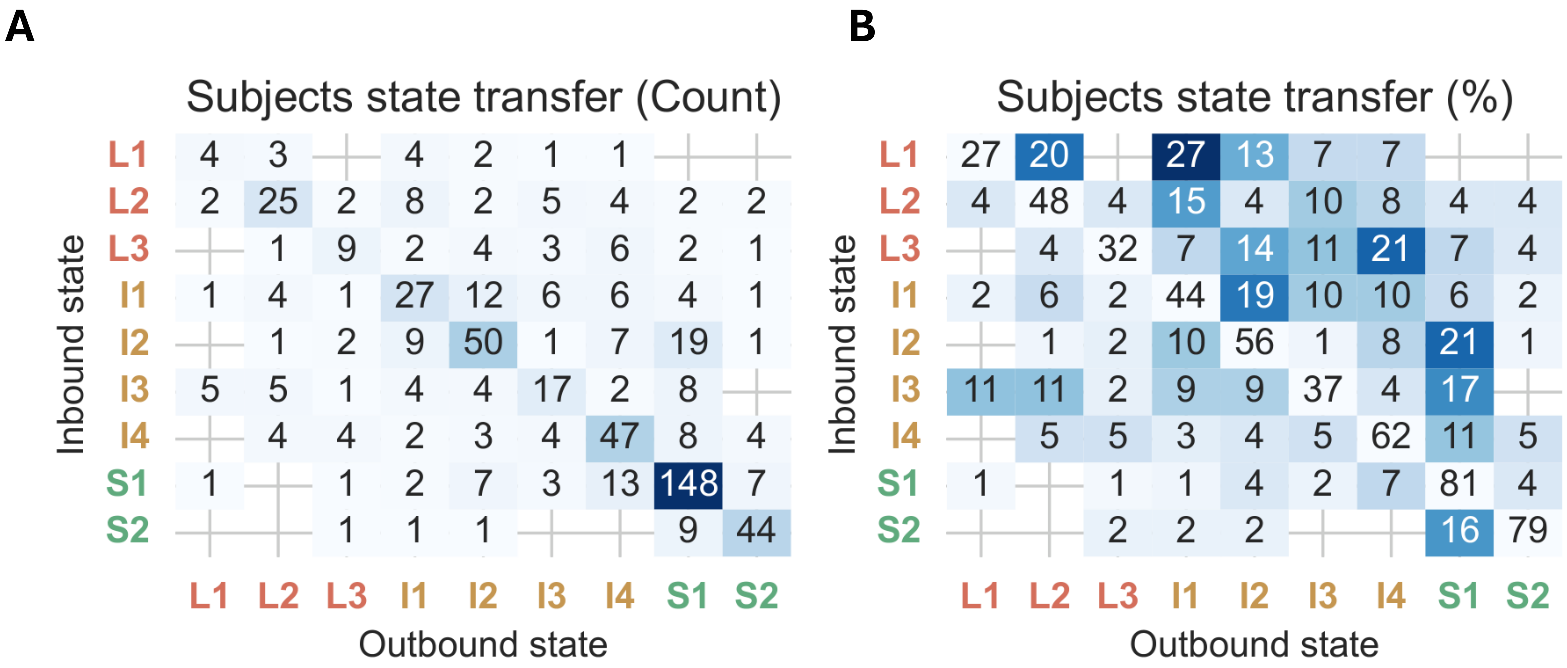



**Supplementary Figure 6**: **Statistics for transitions observed between microbiome states.** Statistics were computed based on microbiome states that were observed in adjacent timepoints in various subjects in the cohort, with *outbound* state being the first timepoint and *inbound* state being the second timepoint: (A) raw counts, (B) values as percentages where each row adds up to 100%. Values ≥10% were further used to display the network shown in **Figure 2A**.

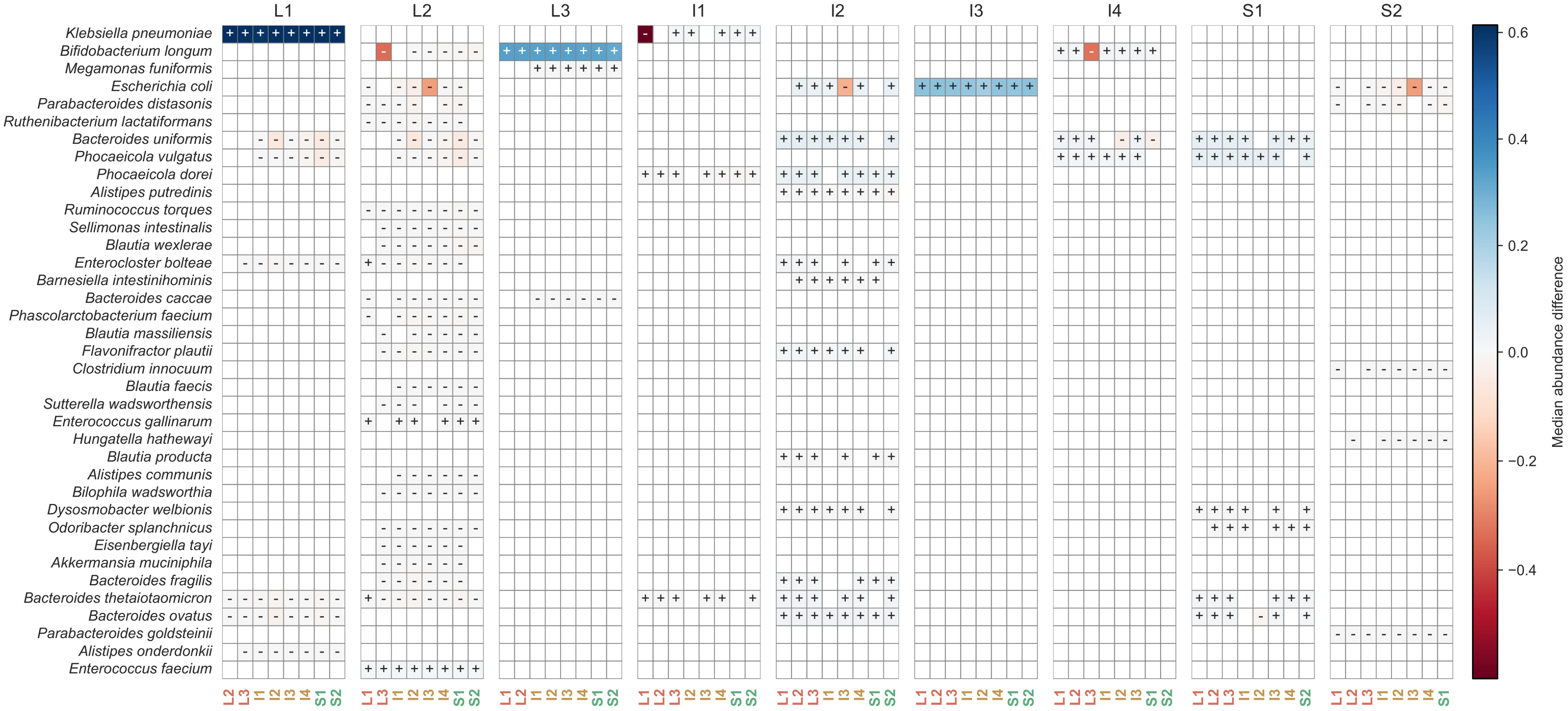


**Supplementary Figure 7**: **Differential abundance analysis for identifying taxonomic signatures for each microbiome state.** Heatmaps displaying for each state (top label) the differentially abundant species when independently compared against other states (bottom label). Only species that were significant in at least 6 out of 8 comparisons for one state (FDR-adjusted) are represented here. Species order is based on hierarchical clustering using median abundances. Annotations describe whether the species is present at higher (+) or lower (-) abundance in the given state (top label). The colormap displays the difference in median abundance between states.

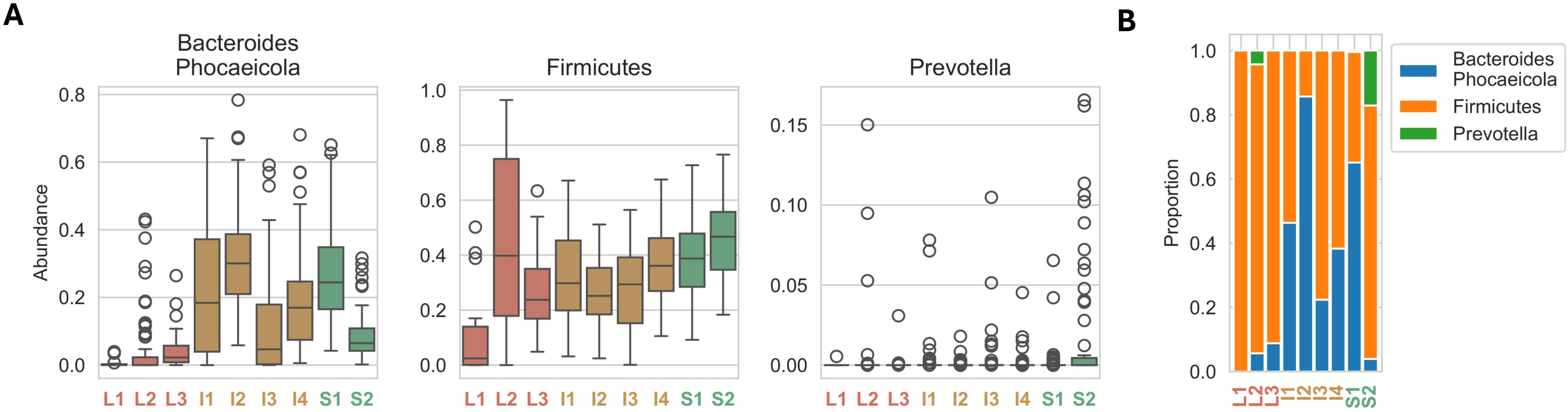


**Supplementary Figure 8**: **Stable states and recovery trajectories are linked to enterotypes.** (A) Abundance distribution of the main families and genera defining known enterotypes, within each state. (B) Proportion of the number of samples classified to each enterotype for each state. Predictions were made using an machine learning model (Keller *et al*. 2024).

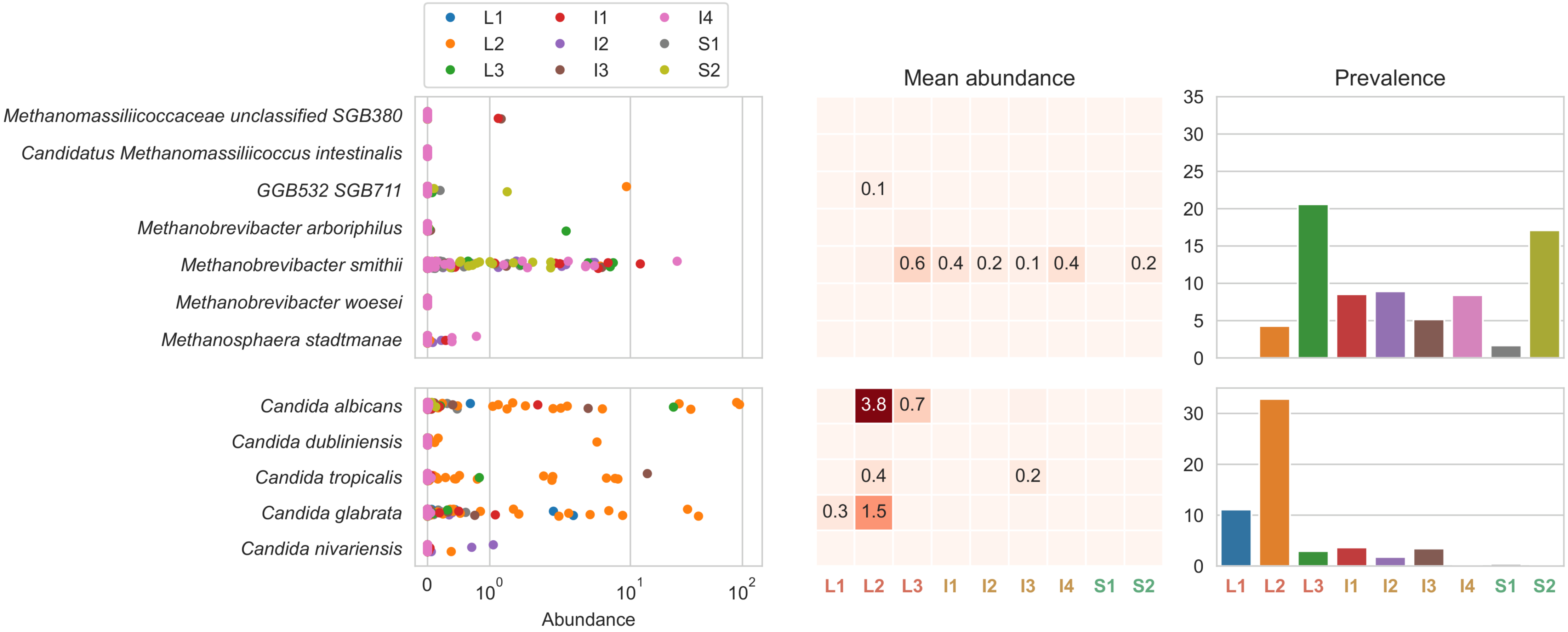



**Supplementary Figure 9**: **Fungal species are enriched in intermediate and low diversity states.** Archaeal (top) and fungal (bottom) species with at least 0.5% relative abundance in a sample are displayed here, with per sample abundance (left), mean abundance per microbiome state (middle) and prevalence across microbiome states (abundance>0.5%, right).

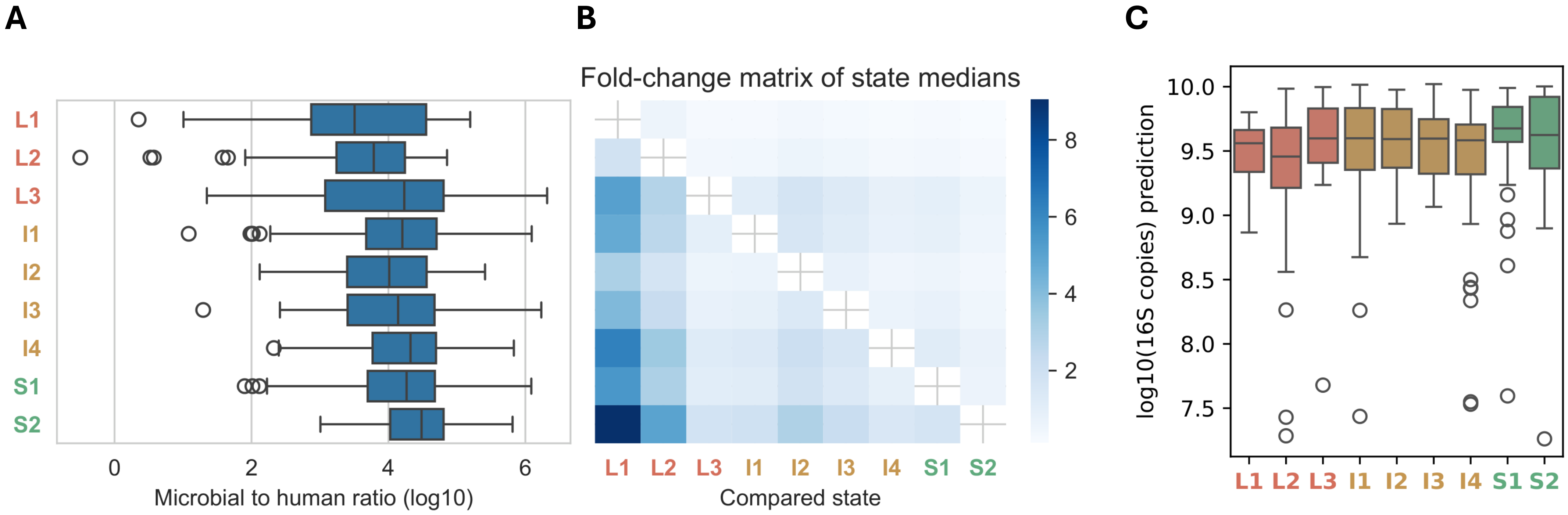


**Supplementary Figure 10: Low diversity states show marginal reduction of microbial reads**. (A) Distribution of the ratio of microbial to human reads. (B) Pairwise fold-change of median microbial to human read ratio values between states. Row labels are shared with (A). (C) Distribution of predicted 16S copy number (log 10) within different states obtained with a machine learning predictor (Wirbel *et al*. 2025).

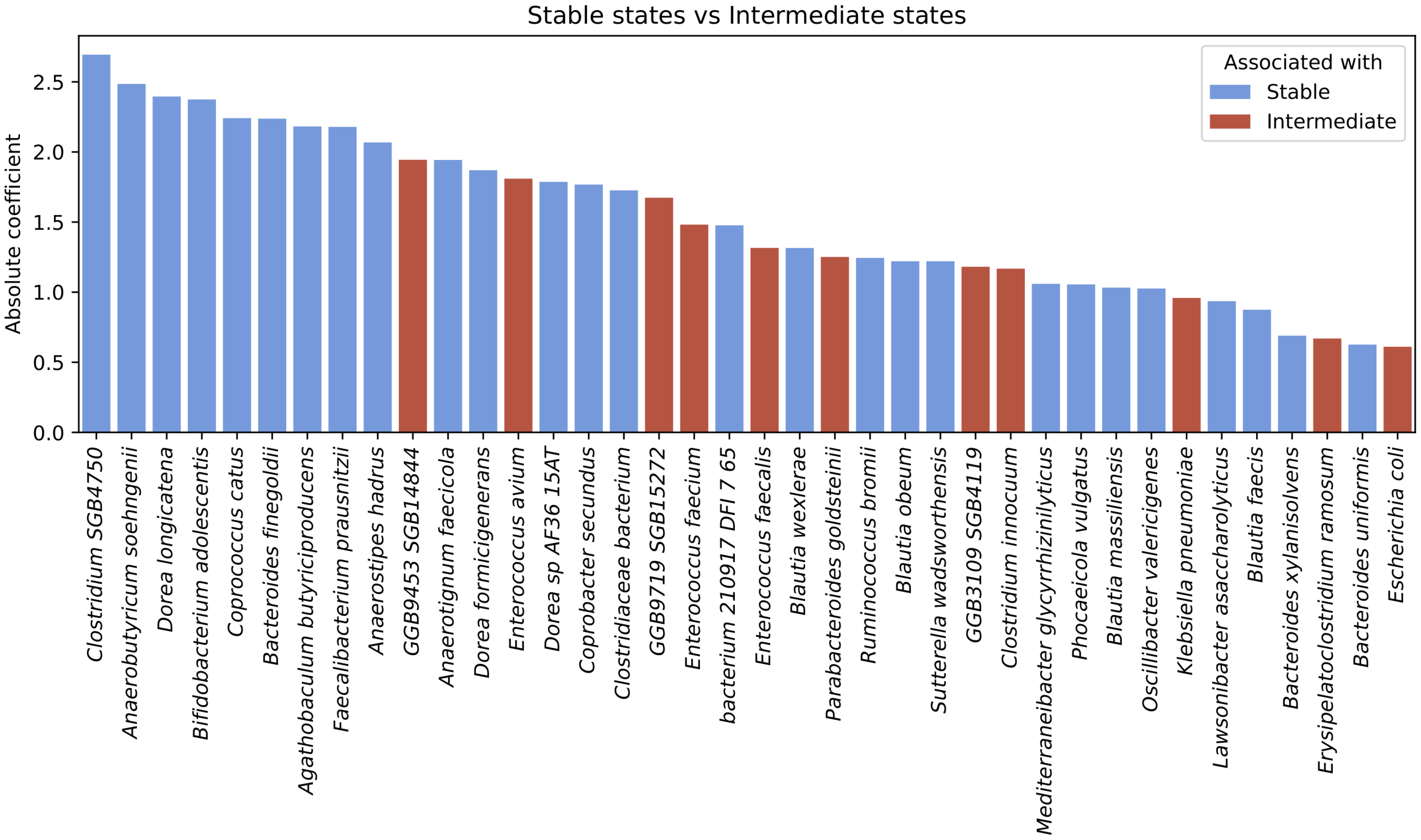


**Supplementary Figure 11**: **Stable states are enriched for lactate and butyrate producers.** MaAsLin2 coefficients of significantly enriched species (q-value $\leq 0.05$) when comparing stable vs intermediate states. Colors were defined based on the coefficient sign.

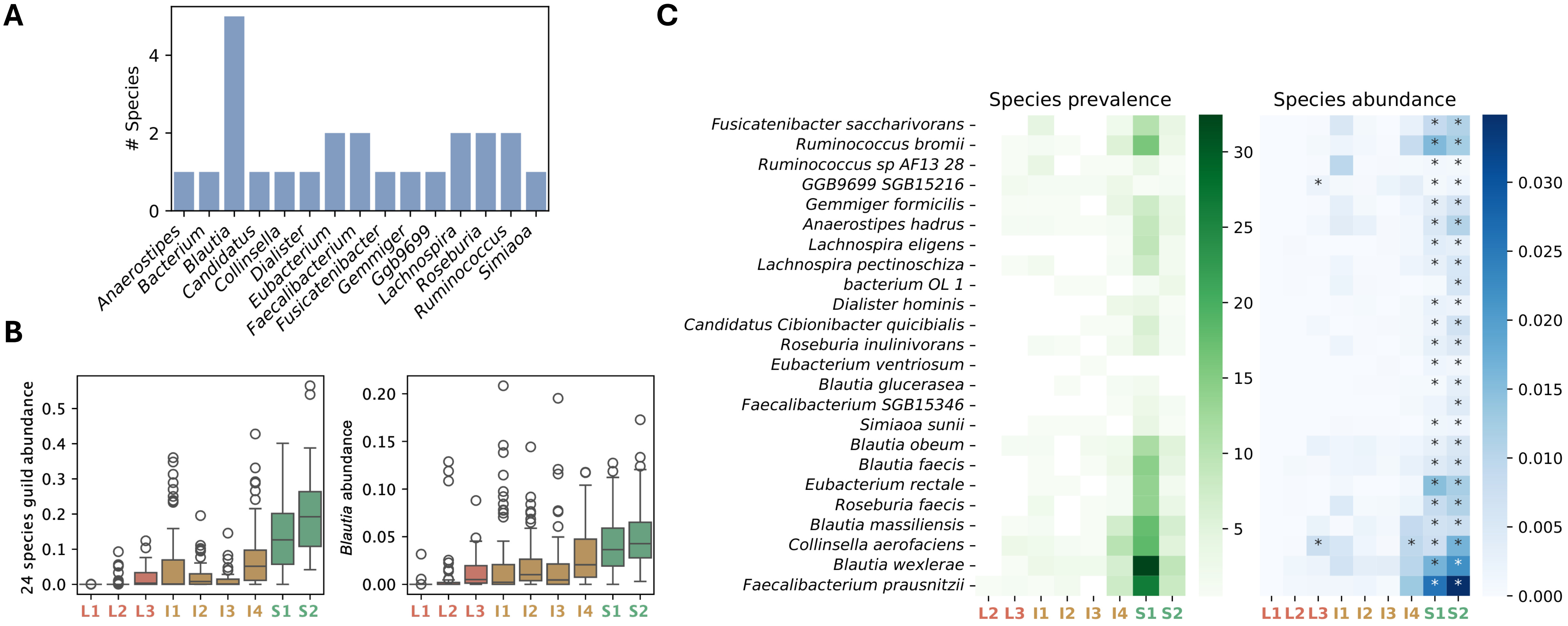



**Supplementary Figure 12**: **The 24-species microbial guild is enriched for *Blautia* species and is associated with stable states**. (A) Number of species per genus in the 24-species microbial guild. (B) Distribution of cumulative abundance of species in the 24-species guild and of *Blautia* species across microbial states. (C) Species prevalence and abundance in each microbial state. A species was considered present if it had a relative abundance $\geq 0.5\%$. No species were found prevalent in L1. Stars indicate significantly greater abundance for a species in one or multiple states compared to others (Mann-Whitney U test, q-value $\leq 0.05$, FDR-adjusted).

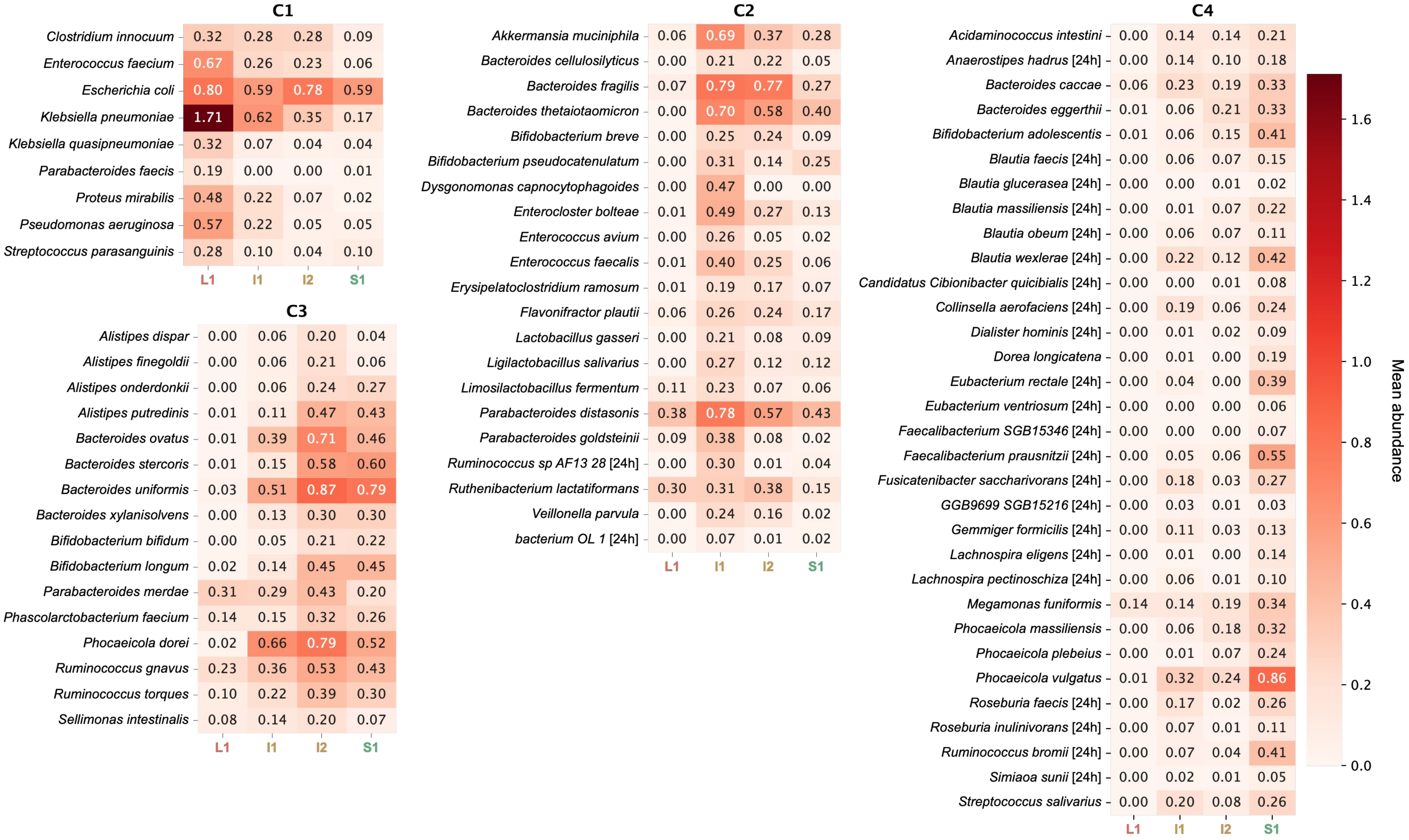


**Supplementary Figure 13**: **Temporal clusters for the main L1→S1 decolonization trajectory.** Heatmaps depict mean species abundance within each microbial state for each species in a species cluster. The same color map was applied for all plots.

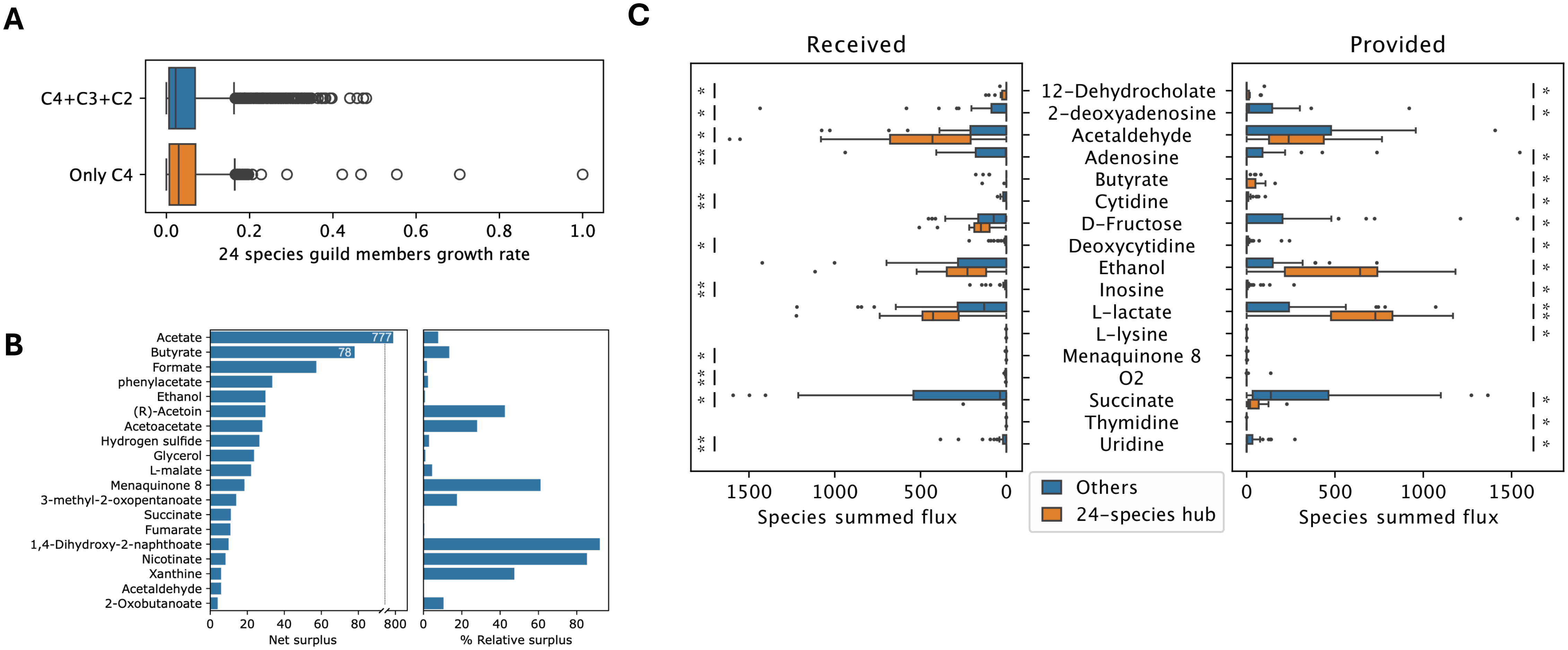


**Supplementary Figure 14**: **The 24-species microbial guild is associated with butyrate production within metabolic models.** (A) Growth rate of species belonging to the 24-species guild modelled with species from C4 and with or without other species from C2, C3. (B) Left: Top 20 metabolites sorted by net surplus (in $mmol·gDW^{-1}·h^{-1}$) with broken x axis. Right: Relative proportion of each surplus metabolite compared to total production. Y-axis labels are shared. (C) Metabolites with significant differences (Mann-Whitney U-test two-sided, FDR corrected) for either received or provided metabolites when comparing species belonging to the 24-species guild vs other species from the C4 cluster (* = p-value ≤ 0.05, ** = p-value ≤ 0.01)

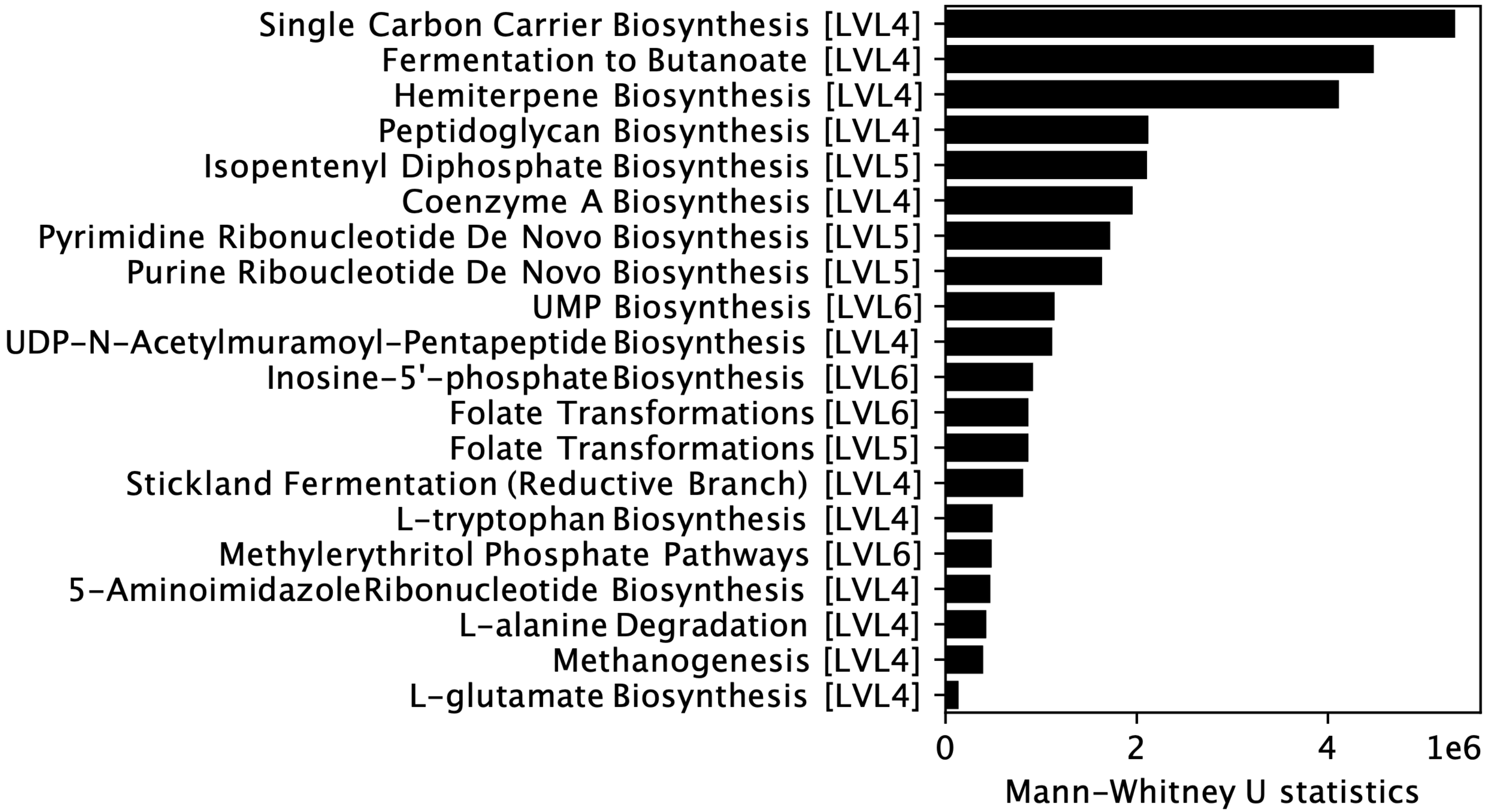


**Supplementary Figure 15**: **States associated with reduced CPE colonization (I4, S1, S2) share a butanoate fermentation signature**. Top 20 pathway classes, ordered by Mann-Whitney U statistics, among groups associated with the (I4, S1, S2) state combination (based on best statistics after q-value<0.05 correction, **Supplementary Table 4**). Group level is indicated in brackets. Only pathway groups with level>3 are displayed here.

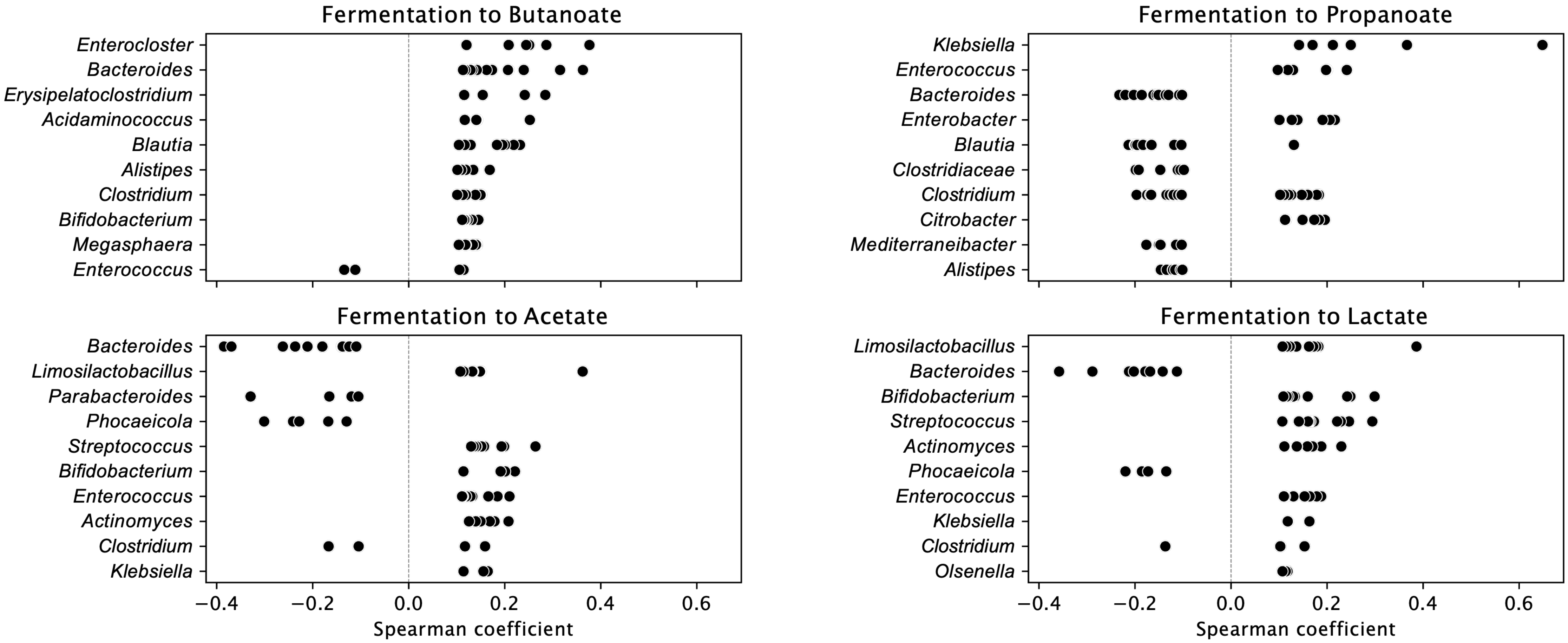


**Supplementary Figure 16**: **Key genera associated with SCFA production.** Species abundance values were systematically correlated with pathway class abundances (Spearman). Only species with q-values (FDR adjusted) $\leq 0.05$ were retained, grouped based on their genus (y-axis) and plotted based on their correlation coefficient ($\rho$, x-axis).

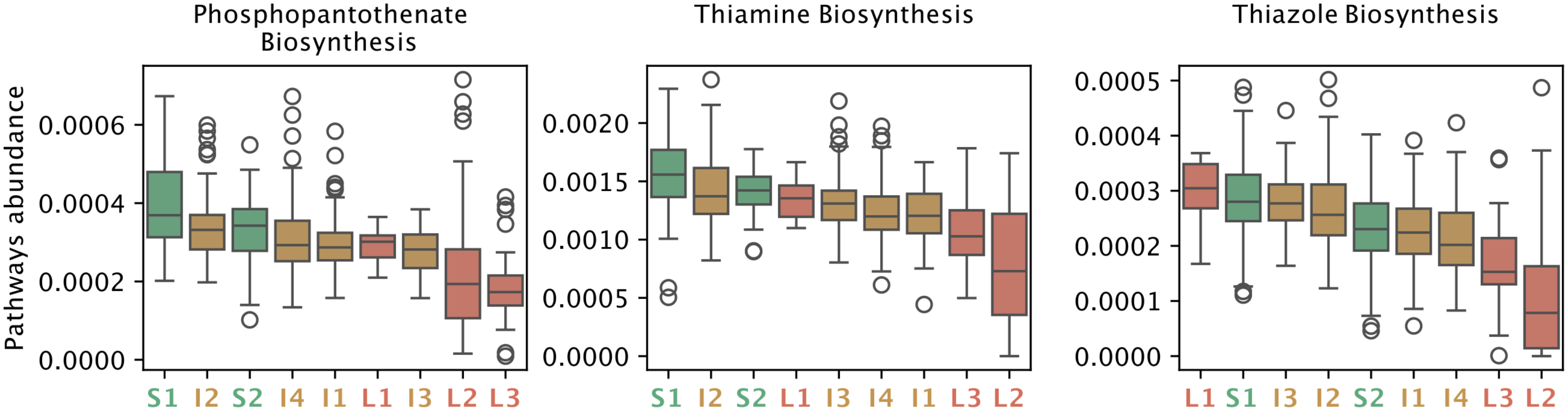


**Supplementary Figure 17**: **Pathways classes associated with stable and intermediate microbiome states.** Boxplots show the distribution of relative abundances for HUMAnN3 pathway classes in different microbiome states (ordered based on decreasing average relative abundances). Plots represent pathways group at various levels, each encompassing one or more pathways, described in **Supplementary Table 5**.

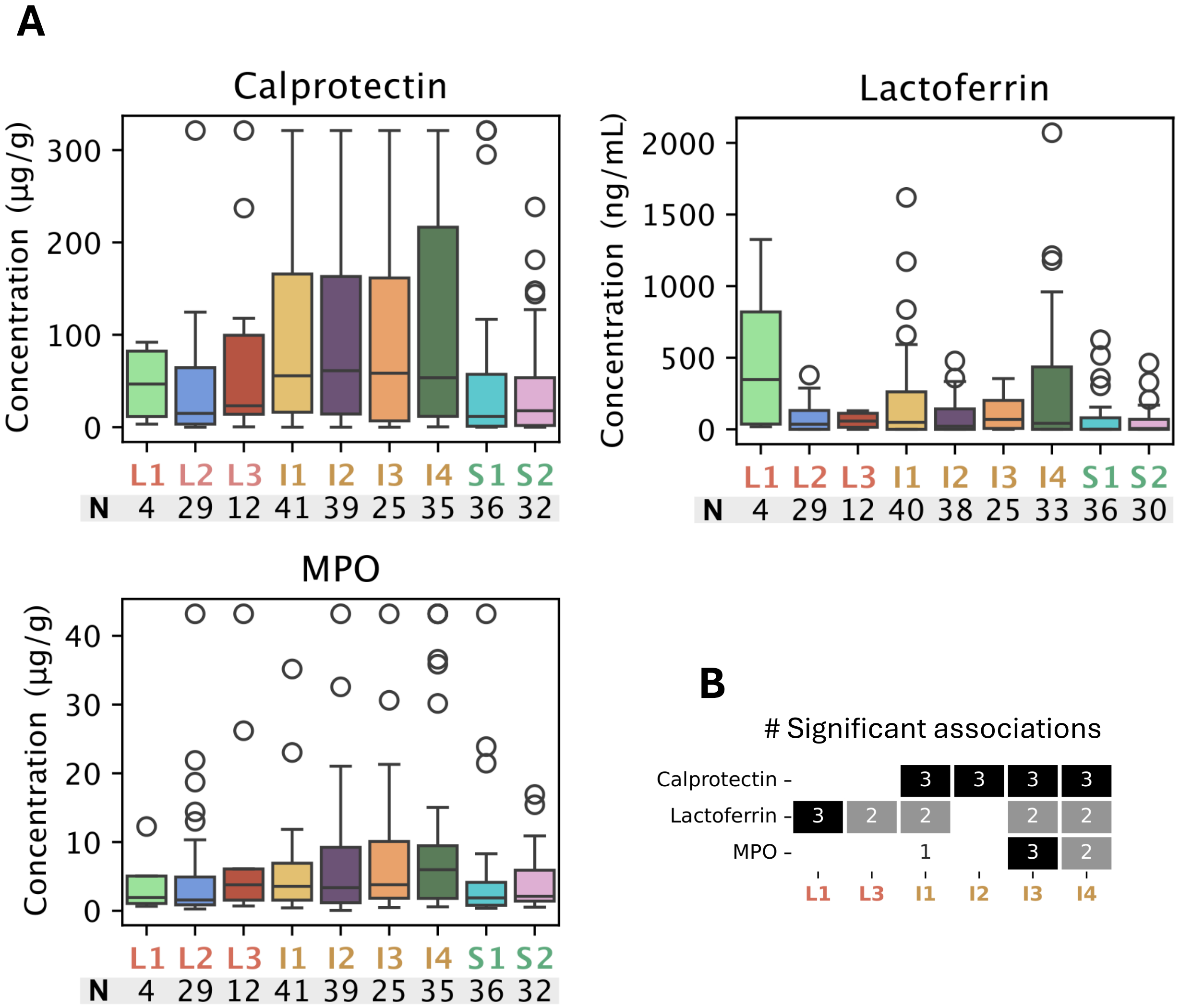


**Supplementary Figure 18**: **Levels of gut inflammation markers across microbiome states**. (A) Boxplots depicting the distribution of inflammation marker concentrations across microbiome states. (B) For each state and biomarker, heatmap displaying the number of significant results (p-value $\leq 0.05$) when systematically compared to other states (Mann-Whitney U test, greater than alternative).

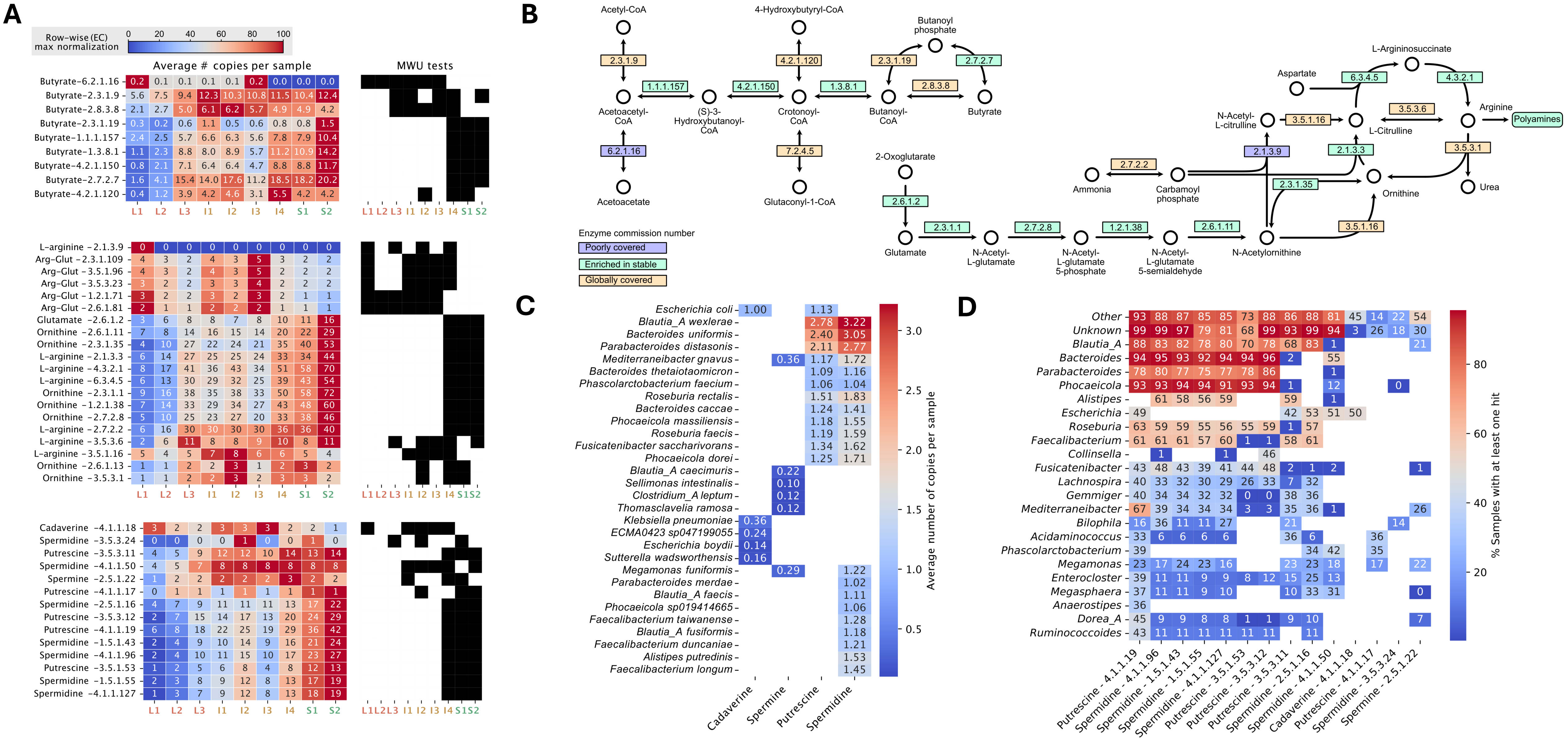


**Supplementary Figure 19**: **Stable states are associated with core butyrate and polyamine synthesis functions**. (A - left) Average number of copies per sample for each EC. Color gradient is defined row-wise with max normalization. (Right) State combination with the highest Mann Whitney U-test statistic after p-value filtering ($< 0.05$) for each corresponding EC on the left. (B) Pathway diagram for ECs covering butyrate and L-arginine metabolism. Reaction colors were manually defined based on values found in A. (C) Percentage of samples with at least one hit for each polyamine synthesis enzyme within S1 and S2 samples for the top 28 genera. (D) Average summed number of copies of the top gene-carrying genera for each polyamine group.

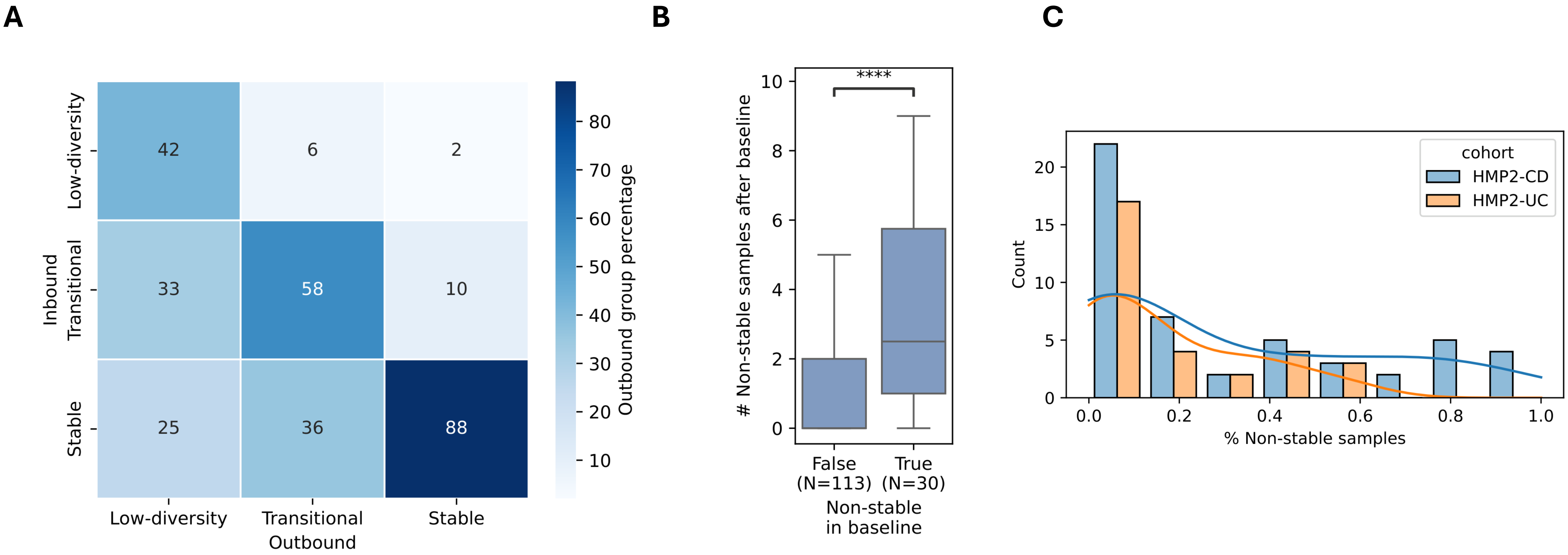


**Supplementary Figure 20**: **Group dynamics are conserved in global cohorts**. (A) Percentage of samples transitioning from each outbound state (columns) to each inbound state, computed across all pairs of consecutive longitudinal samples. (B) Distribution of the number of non-stable samples after baseline in post-antibiotic recovery studies, comparing individuals with at least one non-stable sample during baseline and those without. P-value is based on a Mann-Whitney U-test (two-sided, **** = p-value $\leq 0.0001$). (C) Histogram of the percentage of non-stable samples across subjects within HMP2 between Crohn’s disease (CD) and Ulcerative colitis (UC) subjects. Lines represent the kernel density estimate of the same distribution.

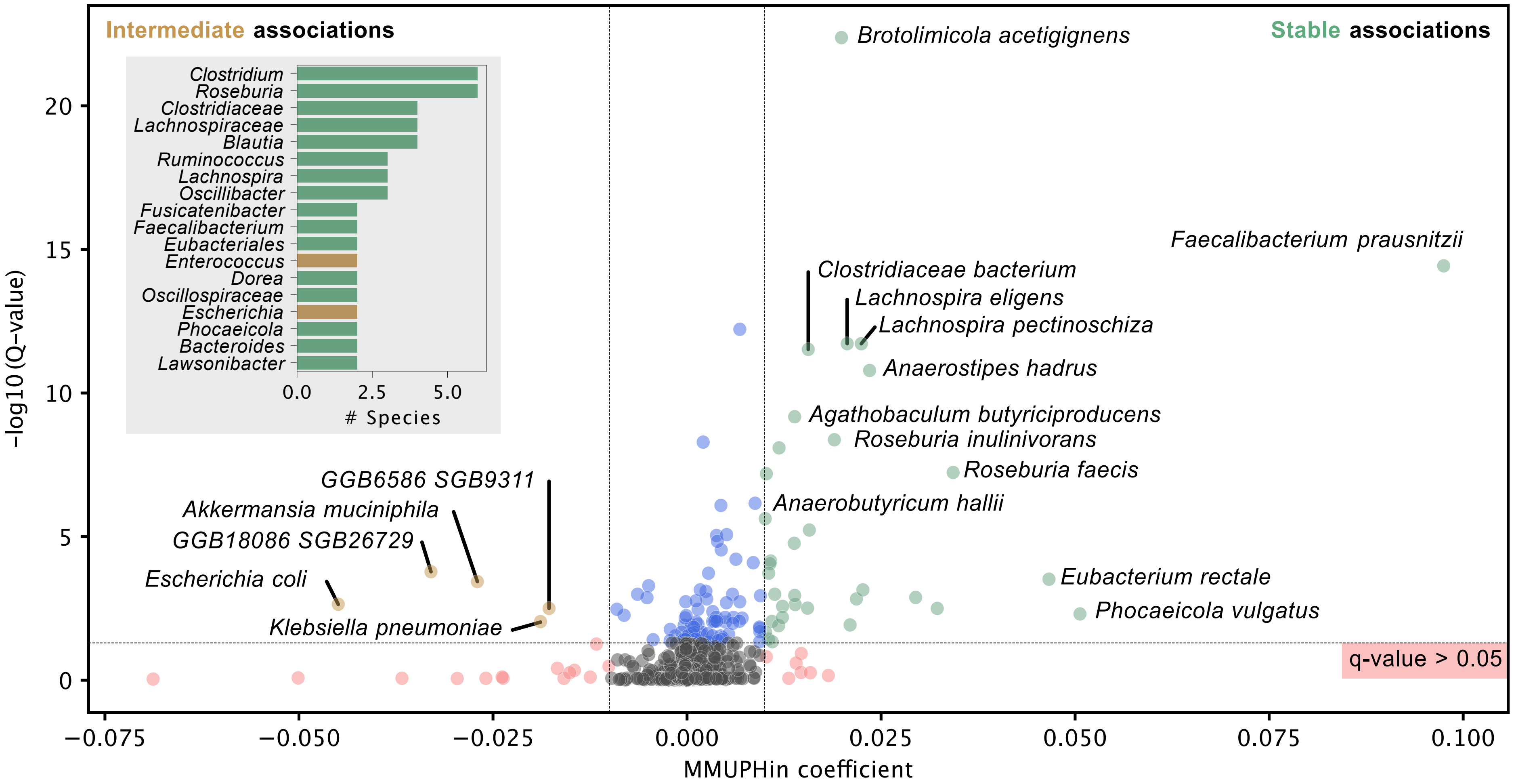


**Supplementary Figure 21**: **Global signatures associated with stable states**. Volcano plot representing batch-effect controlled differential abundance analysis between stable and intermediate samples. Dotted lines represent thresholds at ± 0.01 (x-axis, coefficient) and 0.05 (y-axis, q-value). Barplot on the top left corner represents the number of species passing those two thresholds for each genus, colored based on their association direction. Only genera with more than one species were displayed in the barplot.

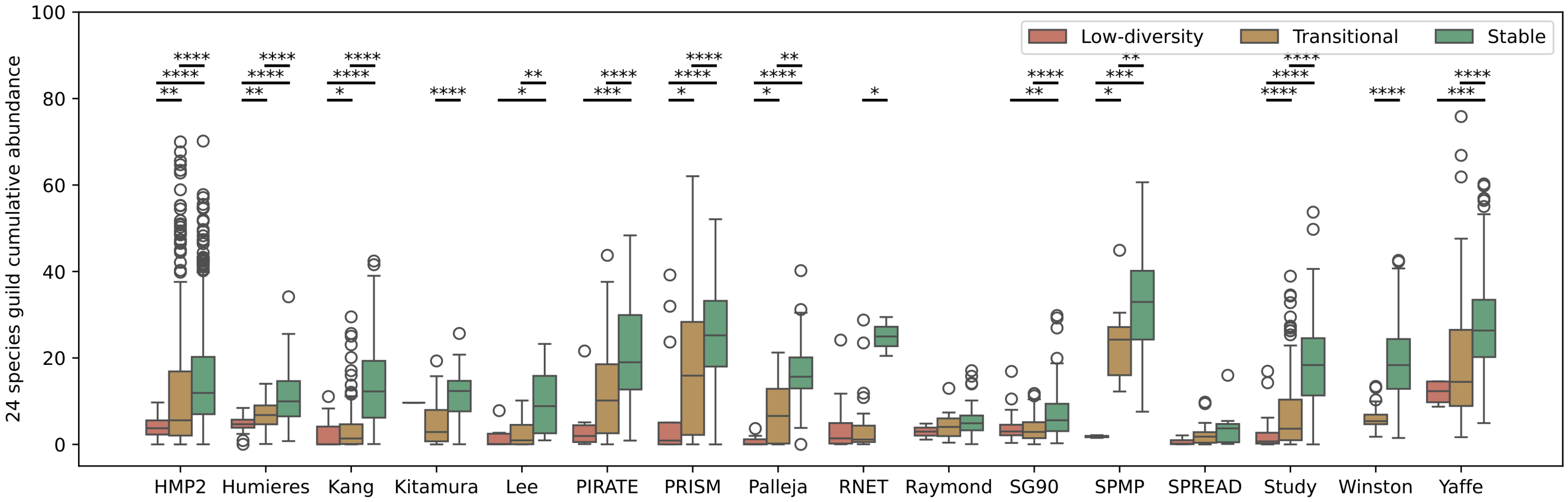


**Supplementary Figure 22**: **Abundance of the 24-species guild remains high in stable samples across all cohorts**. Sample-wise cumulative abundance of guild members across cohorts. P-values are based on Mann Whitney U-tests (two-sided, * = p-value $\leq 0.05$, ** = p-value $\leq 0.01$, *** = p-value $\leq 0.001$, **** = p-value $\leq 0.0001$). Refer to **Supplementary Table 9** to see the number of samples within each distribution.

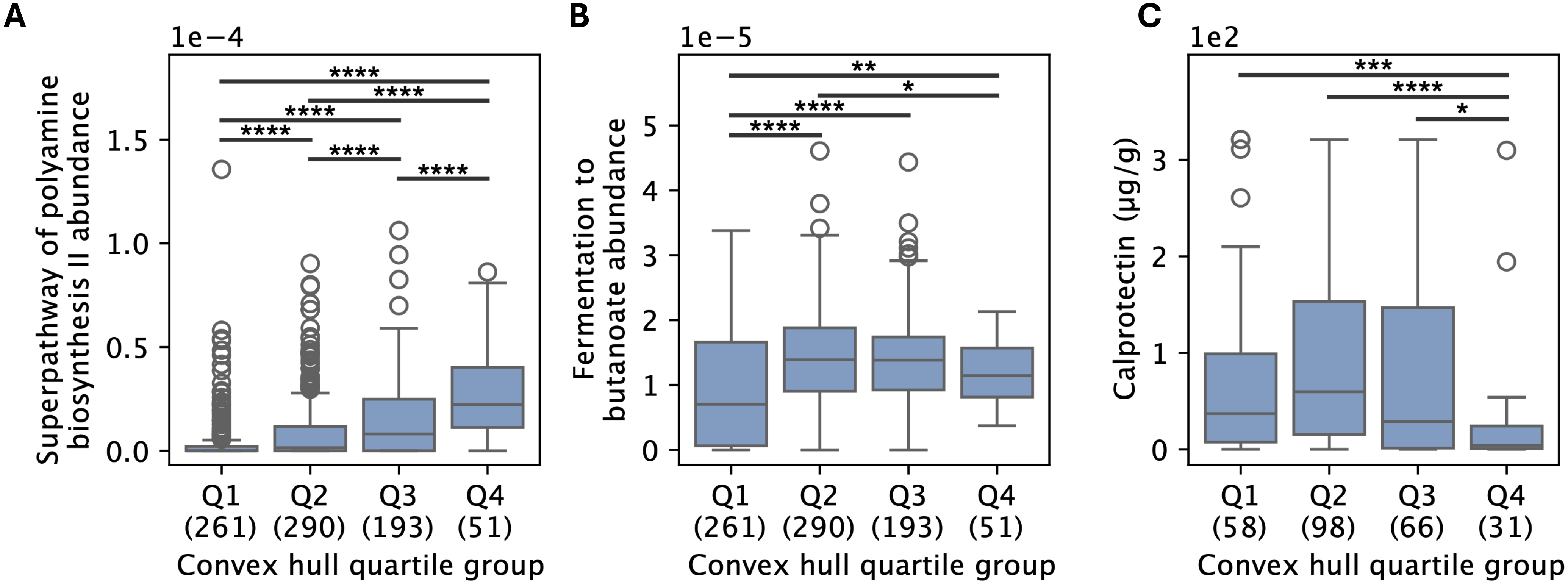


**Supplementary Figure 23**: **The global recovery axis recapitulates pathway- and inflammation-level observations.** All samples were split into quartile groups based on their projection onto the global recovery axis (convex hull projection), from group 1 (lowest 25% of projection values) to group 4 (highest 25%). The panels show the distribution across quartile groups of (A) superpathway of polyamine biosynthesis II relative abundance, (B) fermentation to butanoate relative abundance, and (C) fecal calprotectin concentration (µg/g; restricted to the 253 samples with calprotectin measurements). (A) and (B) are restricted to the 795 samples with pathway data (our study with Kang). P-values are based on Mann Whitney U-tests (two-sided, * = p-value $\leq 0.05$, ** = p-value $\leq 0.01$, *** = p-value $\leq 0.001$, **** = p-value $\leq 0.0001$). Bracket values indicate the number of samples in each quartile.
